# Digital surveillance of influenza-like illness using online search trends: A nationwide cross-validation study with primary health care syndromic data

**DOI:** 10.64898/2026.12.07.26369824

**Authors:** Lucas M. Dias, Maria Célia S. L. Cunha, Gerson G. Cunha, Walisson A. Araujo, Izabel Marcilio, Pablo I. P. Ramos, Roberto Carreiro, Manoel Barral-Netto, Juliane F. Oliveira

## Abstract

**Background:** Google Trends (GT) search data are widely proposed for early warning of infectious disease outbreaks, but they are usually benchmarked against slow, aggregated official reports rather than the high-frequency data used in syndromic surveillance. We assessed whether GT search activity for influenza-like illness (ILI) reflects the behaviour of ILI-related primary health care (PHC) encounters over time in Brazil, to evaluate GT as an auxiliary indicator for situational awareness.

**Methods:** We analysed weekly GT series (Diseases, Symptoms and Drugs term categories) and ILI-related PHC encounters for the 27 Brazilian federative units from January 2023 to August 2025. To assess whether GT can serve as an auxiliary indicator of ILI activity, we first examined whether each state–category combination showed a stable association with PHC encounters, using rolling-window Pearson correlation with bootstrap confidence intervals. We then identified growth periods in both series with a Bayesian exponential growth model and assessed whether each PHC growth event was matched by a GT growth signal within ±3 weeks. We compared the proportion of PHC growth events captured between stable and unstable combinations. Finally, we tested the association between stability and state Brazilian Connectivity Index (BCI), digital connectivity using Spearman’s correlation.

**Results:** Both series showed concomitant seasonality. A stable association in at least one term category was found in 20 of 27 states (13 states for Diseases, 13 for Drugs and 9 for Symptoms); the seven states without one (AL, AM, BA, PB, RN, RO and SE) were all in the North and Northeast regions, and the BCI was moderately associated with stability (Spearman ρ = 0.549, p = 0.003). Overall, 445 of 546 PHC growth events (81.5%) were captured by a GT growth signal within ±3 weeks: 87.8% in state–category combinations with a stable correlation versus 76.9% in unstable ones (OR 2.16, 95% CI 1.32–3.62; Fisher’s exact test p = 0.001). Most PHC growth events had a GT signal in the same week or up to three weeks before (61.9%), but a sizeable share (19.6%) had it only 1 to 3 weeks after the event. GT signals were usually close to a PHC growth event (PPV 81.7%; 95% CI 79.6–85.0% across term categories), but their absence was much less informative (NPV 53.8%; 95% CI 53.4–54.6% across categories).

**Conclusions:** GT tracked ILI-related PHC encounters in most Brazilian states, mainly in a short window around PHC growth events, and agreement was better where the correlation was stable and in states with improved digital connectivity. GT is therefore better suited as an open auxiliary indicator for situational awareness, complementing monitoring aggregated PHC data when it is delayed or unavailable, rather than as an early-warning tool.

## Introduction

Outbreaks of infectious disease represent a significant risk to public health [1], and robust surveillance systems with early warning capabilities are crucial for effective response [2]. Lessons learned from the COVID-19 pandemic highlight the importance of leveraging alternative data streams to enhance traditional health surveillance globally [3–5]. In this context, digital surveillance, i.e., the use of digital data for the purpose of public health surveillance, has emerged as a promising complementary tool to early warning systems (EWS) [6].

As technological advances unfold and digital communication becomes increasingly embedded in daily life, the systematic collection and analysis of digital data provide invaluable information for establishing event-based surveillance (EBS) systems. Within this framework, data from search engines, social media, and media outlets operate as proxies for health-seeking behaviors and symptom self-reporting, allowing for real-time monitoring of relevant information complementary to health surveillance [6, 7].

Digital data for EBS has been used for real-time monitoring, early warning and forecasting the volume and spread of outbreaks [7–10]. A scoping review on the use of digital data for EWS found that search engines are the most frequently used digital data source for such systems, particularly Google Trends (GT), a Google tool that generates data on geographical and temporal patterns according to specified keywords. When compared to official reports, search query data demonstrated overall high accuracy, while achieving moderate leading times (detecting outbreaks 1-3 weeks earlier than official reports) [6]. However, lead time is typically established against official case notification data that is aggregated and released at low temporal resolution, rather than against the granular, high-frequency data that syndromic surveillance systems are actually designed to account for [2, 11–13]. Given such a low-resolution benchmark, almost any near-real-time data stream will seem to “anticipate” official reporting, simply because the comparator itself is slow, not because the digital signal precedes the underlying epidemiological event.

In parallel, dedicated syndromic surveillance systems, relying on data such as primary health care (PHC) encounter records and over-the-counter drug sales, offer considerably more sophisticated benchmarks: they are collected at fine geographic granularity, can be frequently updated, and have documented potential for genuine early detection [12]. Critically, however, these data sources are rarely openly available: drug sales data may be only available through commercial vendors, and PHC data, depending on the country, may be immediately accessible at the point-of-care but reach surveillance systems with delays that compromise real-time use [14], limiting their operational capabilities. As a result, the true added value of online search trends, its performance not against slow, aggregated official statistics, but against the finer-grained, faster data that syndromic surveillance systems already provide, remains poorly characterized.

This distinction matters for interpretation. Despite its widespread use, digital data availability and representativeness varies considerably, reflecting culturally distinct patterns of web usage and disparities in internet access [15]. GT data captures public awareness rather than the actual occurrence of disease, and its interpretation should account for biases arising from exposure to media noise and exaggerated public concern [6, 15]. Furthermore, because search volume rises only once a meaningful share of the population is symptomatic and searching, aggregated GT signals detectable at coarse geographic levels (e.g., state level) likely reflect transmission that is already underway or has recently occurred, rather than transmission yet to be confirmed by local health care managers, an important caveat when GT is marketed as an “early warning” tool rather than a “situational awareness” one. For these reasons, GT data for EBS should act as a complement, rather than replace, traditional health surveillance [15].

In this work, we evaluate the capabilities of using data from searches for influenza-like illness (ILI) terms in the context of a digital, data-driven EBS system in Brazil, benchmarking it directly against weekly PHC encounter data. Specifically, our objectives are to: (i) examine, for predefined groups of ILI-related GT search terms, how closely each is associated with local weekly ILI trends in PHC encounter data; (ii) assess whether GT search activity reflects the concurrent behaviour of ILI-related PHC encounters over time; and (iii) evaluate the feasibility of GT data as a reliable auxiliary indicator for maintaining public health situational awareness when official, PHC data are delayed or unavailable. In doing so, we aim to cautiously provide local health care managers with an interpretable, openly available method to complement, rather than substitute for, existing syndromic surveillance systems.

## Methods

### Data sources

We analysed weekly time series of ILI-related PHC encounters and GT search volume from January 2023 to August 2025, aggregated at the federative unit (state) level, the finest geographic resolution at which GT data are openly available for Brazil.

PHC data were obtained from the Brazilian Health Information System for Primary Care (SISAB), which records all publicly funded PHC encounters nationwide, with the reason for each encounter coded using the International Classification of Diseases (ICD-10) or the International Classification of Primary Care (ICPC-2). Encounters were classified as ILI-related using a pre-specified list of 50 diagnostic codes, following the approach of Cerqueira-Silva et al. [11].

GT data were retrieved on 10 March 2026 with pytrends, an unofficial Python interface to Google Trends, for a pre-defined list of Portuguese-language ILI-related terms grouped into three categories: diseases, symptoms and drugs (Table 1). Each term was queried individually for each of the 27 federative units, in a single request covering the whole study period (1 January 2023 to 10 August 2025), for web searches across all search categories. For a period of this length, Google Trends returns a weekly series scaled from 0 to 100 relative to the peak search interest for that term, state and period. Category-level series were obtained by summing, week by week, the series of all available terms in the category; because the summed series is no longer bounded to 0–100, each was rescaled to its peak, min–max normalized to 0– 100 and smoothed with a 5-week moving average [16] (<u>Supplementary Text S1</u>).

**Table 1:**
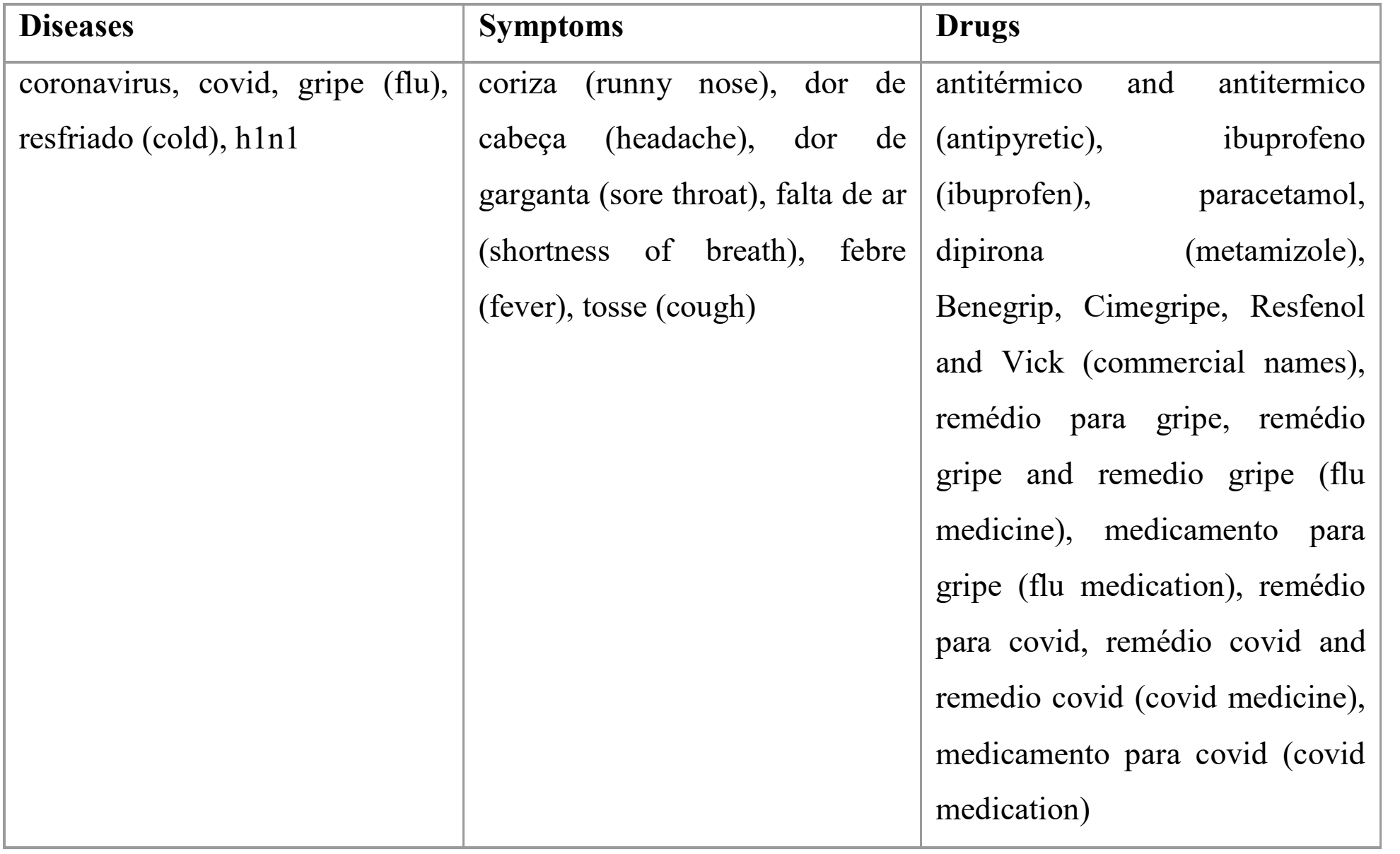
List of Portuguese (English) terms relevant to ILI events in Brazil, grouped by symptoms, diseases, and drugs.

| **Diseases** | **Symptoms** | **Drugs** |
|---|---|---|
| coronavirus, covid, gripe (flu), resfriado (cold), h1n1 | coriza (runny nose), dor de cabeça (headache), dor de garganta (sore throat), falta de ar (shortness of breath), febre (fever), tosse (cough) | antitérmico and antitermico (antipyretic), ibuprofeno (ibuprofen), paracetamol, dipirona (metamizole), Benegrip, Cimegripe, Resfenol and Vick (commercial names), remédio para gripe, remédio gripe and remedio gripe (flu medicine), medicamento para gripe (flu medication), remédio para covid, remédio covid and remedio covid (covid medicine), medicamento para covid (covid medication) |

Finally, we obtained the 2024 edition of the Brazilian Connectivity Index (Índice Brasileiro de Conectividade, BCI), a composite indicator of internet infrastructure and access published for each federative unit by the National Telecommunications Agency (Anatel) [17].

### Statistical analysis

#### Seasonality

For descriptive purposes, seasonality of the national PHC series and of each GT category series (5-week moving averages) was assessed with the Friedman test, with calendar year as the blocking factor and epidemiological week as the repeated measure. Only the complete years 2023 and 2024 were included in this test.

#### Temporal association between GT and PHC series

Because the relationship between search activity and PHC encounters may hold in some periods and break down in others, for instance when searches respond to media coverage or transient public concern [6], we used rolling-window rather than static correlation, capturing both the strength of the association and the periods in which it held.

For each of the 81 state–category combinations (27 states × 3 categories), we computed rolling Pearson correlation coefficients (3-week window, 1-week step) between the 5-week moving-average PHC and GT series, synchronously (lag 0) and with the GT series shifted by 1 to 3 weeks (GT at week t−k compared with PHC at week t). The 5-week moving average was selected after testing windows of 0 (unsmoothed) to 5 weeks, as it yielded the highest proportion of weeks with r > 0.5 between GT and PHC series (55.8%, compared with 40.5% for the unsmoothed series).

Uncertainty was quantified with the moving block bootstrap (1,500 resamples; 6-week blocks to preserve short-term autocorrelation), applied to the series of weekly rolling correlation coefficients. Each resample was summarized by its median. The 95% confidence interval (CI) was defined by the 2.5th and 97.5th percentiles of the resulting distribution of medians. Then, for each state–category combination, the optimal lag was the lag (0–3 weeks) with the highest CI lower bound (CI-LB). The association between GT and ILI-related PHC series was classified as stable if this CI-LB was ≥ 0.50, our threshold for a practically relevant correlation. Stability therefore refers to the summary correlation over the whole study period, not to every weekly window. For each state, the optimal category was the one with the highest CI-LB (Table S1).

The association between state BCI and the CI-LB, at the optimal lag, was assessed with Spearman’s rank correlation.

### Growth signals

Correlation describes how closely the two series move together over the whole period, but not whether periods of rising search interest coincide with increases in PHC encounters, which is what matters for using GT as a real-time auxiliary indicator. We therefore identified growth periods in both series with a Bayesian exponential growth model [18]. For each state, the weekly (unsmoothed) GT category series and the PHC series per 10,000 inhabitants were min–max rescaled between values 1 and 2, and the model was fitted within 8-week sliding windows (1-week step), where is a scaling parameter, the growth rate, t the window’s reference time point and a stochastic error term that is assumed to follow a normal distribution with mean zero and variance. The posterior probability P(γ > 0) of each window was assigned to its last week, so that each weekly estimate uses only data available up to that week, as in real-time monitoring; a week was flagged as a growth signal when P(γ > 0) ≥ 0.75. Priors and sampling details are given in <u>Text S2</u>. Because the first estimate requires eight weeks of data, these analyses start in February 2023.

#### Concordance between GT and PHC growth signals

In the PHC series, isolated growth weeks (no other growth week within the two preceding or two following weeks) were removed, and consecutive growth weeks, allowing a one-week gap, were grouped into PHC growth events, each represented by its first week (the PHC growth signal) [12]. Each PHC growth signal was matched to at most one GT growth week within ±3 weeks: the preceding matched GT growth week in [T−3, T] and, failing that, to the delayed matched GT growth week in [T+1, T+3]. PHC growth signals with no matched GT growth week within ±3 weeks were classified as missed.

Sensitivity was computed at the event level, as the proportion of PHC growth events matched to a GT growth signal. Specificity, positive predictive value (PPV) and negative predictive value (NPV) were computed at the week level, classifying each week according to whether it lay within ±3 weeks of a PHC growth event and whether GT flagged growth in that week (true positive: GT signal near a PHC event; false positive: GT signal with no PHC event nearby; false negative: no GT signal near a PHC event; true negative: neither). Finally, to relate both analyses, we compared the proportion of PHC growth events captured by a GT growth signal between stable and unstable state–category combinations using Fisher’s exact test (odds ratio with exact conditional 95% CI), and confirmed the result with a permutation test that shuffled whole states to account for clustering within states. Specificity, PPV and NPV, calculated for each combination, were compared between stable and unstable combinations with the Mann-Whitney U test. Results by term category were compared with Fisher’s exact test, and the association of each metric with the CI-LB at the optimal lag was assessed with Spearman’s rank correlation across the 81 combinations.

Analyses were performed in Python (version 3.9.13). The code and the GT series are available at GitHub repository [19].

#### Ethical considerations

This study used only aggregated, anonymized weekly data on PHC encounters and publicly available GT search volumes; no individual-level data were accessed. The study protocol and procedures were reviewed and approved by the Ethical Review Board of Oswaldo Cruz Foundation – Fiocruz Bahia (protocol CAAE 61444122.0.0000.0040).

## Results

### National overview: PHC encounters and GT search activity

Between January 2023 and August 2025, both the PHC and GT series showed marked seasonal variability (Friedman test, 2023–2024: χ² = 96.30 for PHC encounters, and 95.62, 91.04 and 96.64 for the Diseases, Symptoms and Drugs categories, respectively; all p < 0.001). A total of 61,671,947 ILI-related PHC encounters were registered in Brazil over the study period, with a weekly median of 449,991 (interquartile range: 331,258–564,203) and peaks at epidemiological week (EW) 21/2023 (771,376 encounters), EW17/2024 (718,594 encounters) and EW21/2025 (765,456 encounters) (Figure 1). GT search volumes recapitulated these seasonal increases closely in all three years and categories, rising during the same epidemic periods (approximately EW07–27/2023, EW07–31/2024 and EW14–28/2025) and peaking in the same weeks as PHC encounters: EW21/2023 for Diseases and Drugs (EW24/2023 for Symptoms), and EW17/2024 and EW21/2025 for all three categories. Disease-related terms showed a rise preceding the other categories in 2023, while drug-related terms became more prominent in 2024 and 2025 seasons (Figure 1).

**Figure 1:**
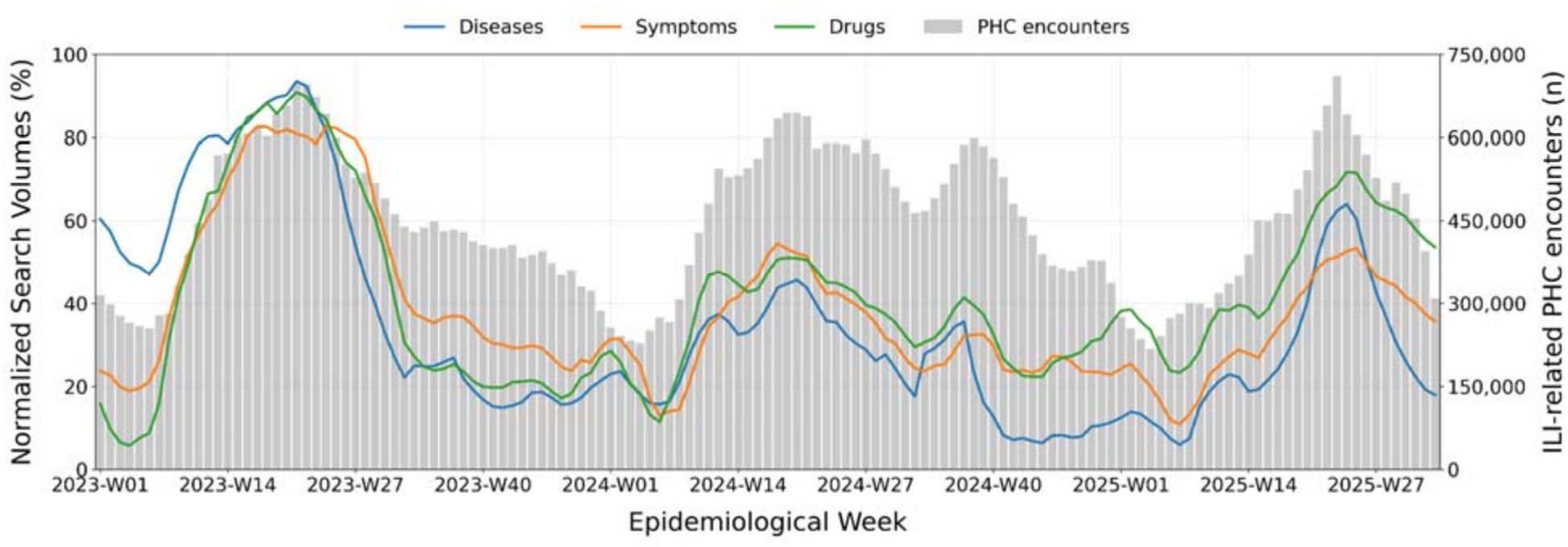
Seasonal variation of GT search activity and ILI-related PHC encounters in Brazil. National weekly time series (5-week moving averages) from January 2023 to August 2025, of normalized GT search volume for the Diseases (blue), Symptoms (orange) and Drugs (green) term categories, and of the number of ILI-related PHC encounters (grey bars, secondary axis). Peak weeks reported in the text refer to the unsmoothed weekly series.

These results show a nationwide seasonal alignment between ILI-related PHC encounters and GT series. We next examined how this association varies over time and across states, to assess whether GT data can serve as a complement for monitoring ILI encounters.

### Temporal association between GT and PHC series

Figure 2 illustrates the rolling correlation in two states with a stable association, showing the two ways in which stability was reached, as well as the periods in which the weekly correlation fell below the threshold: in São Paulo, the PHC and GT (Diseases) series were synchronous at lag 0 (Figure 2A), while in Rio de Janeiro, the PHC and GT (Drugs) series reached a stable correlation at a 2-week lag (Figure 2B).

**Figure 2:**
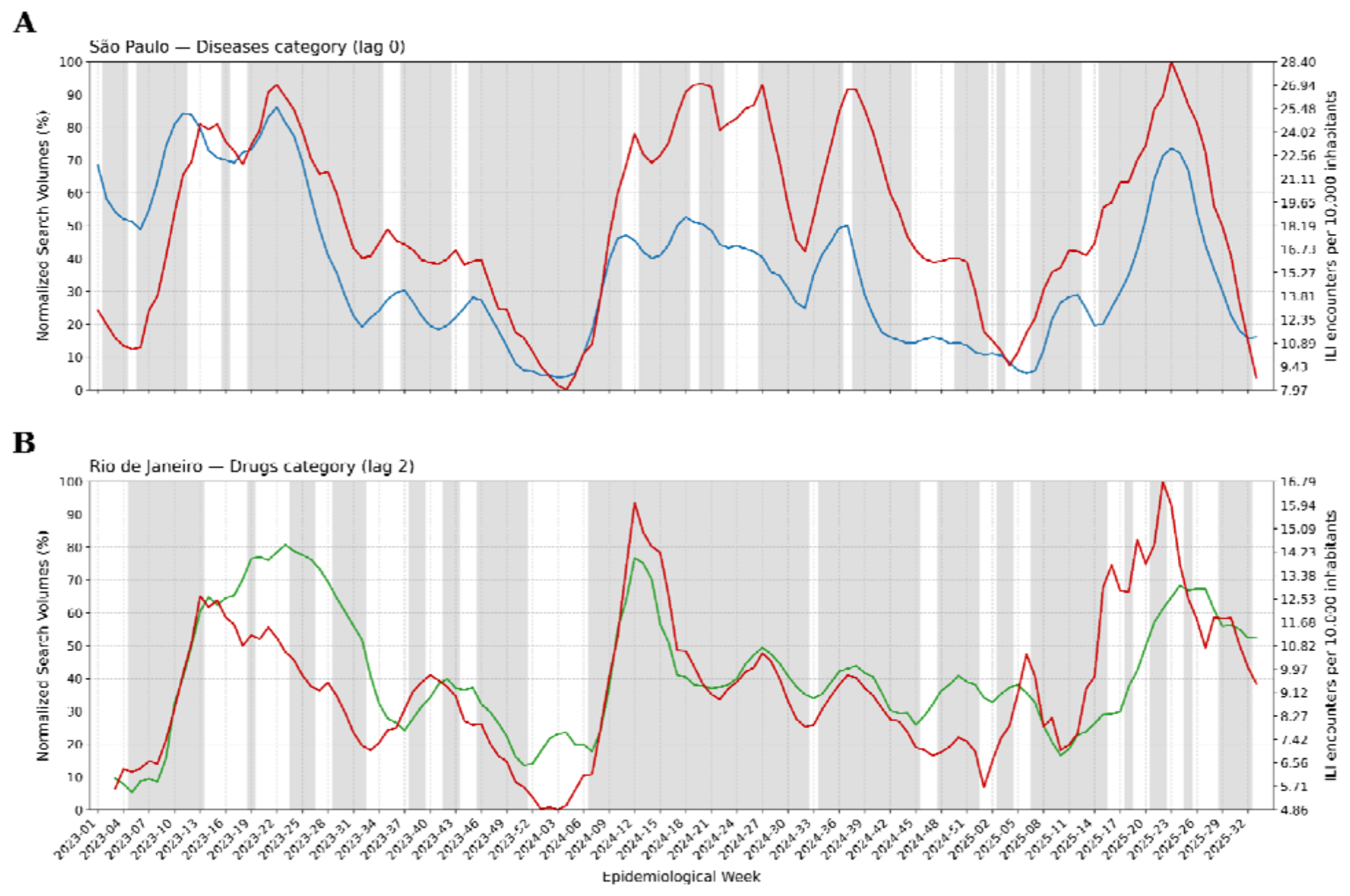
Rolling correlation between GT search volume and ILI-related PHC encounters in two states with a stable association. (A) São Paulo, Disease category, lag 0: CI-LB of the median rolling correlation = 0.89. (B) Rio de Janeiro, Drugs category, GT lagged by 2 weeks (GT at week t−2 paired with PHC at week t): CI-LB = 0.66. Blue and green lines: normalized GT search volume (Diseases and Drugs, respectively; left axis). Red lines: ILI-related PHC encounters per 10,000 inhabitants (right axis). All series are 5-week moving averages. Grey shading marks weeks in which the rolling correlation was ≥ 0.50.

The association between GT and PHC series was heterogeneous across states and term categories (Figure S2; 95% CIs by state, category and lag in <u>Figure S1</u>). Disease-related terms showed a stable association in 13 of 27 states (48.1%; AC, AP, CE, GO, MG, MS, PR, RJ, RR, RS, SC, SP and TO), drug-related terms in 13 (48.1%; CE, DF, ES, GO, MG, MT, PA, PI, PR, RJ, RS, SC and SP), and symptom-related terms in 9 (33.3%; CE, GO, MA, MG, PE, PR, RS, SC and SP). From the 35 stable state–category combinations, 24 were already stable at lag 0 (Diseases, 10; Symptoms, 7; Drugs, 7) and 11 became stable only after lag shifting; the number of states with a stable association in at least one category increased from 12 at lag 0 to 20 when shifting was applied.

Overall, 74.1% of federative units (20 out of 27) showed a stable association in at least one category (Figure S2). Seven states (CE, GO, MG, PR, RS, SC and SP) were stable in all three categories, Rio de Janeiro in two (Diseases and Drugs), and the remaining 12 in only one. The seven states with no stable association in any category, even after lag shifting (AL, AM, BA, PB, RN, RO and SE), were all located in the North and Northeast regions.

These results reveal substantial heterogeneity in the strength and consistency of the association between GT search activity and PHC-recorded ILI encounters across Brazilian states and term categories. The concentration of unstable associations in the North and Northeast regions suggests that factors other than ILI activity itself, such as differences in internet access, may shape GT search patterns in these states, a hypothesis we examine in the next section.

### Digital connectivity and correlation stability

State-level BCI was moderately and positively associated with the CI-LB of the correlation at the optimal lag (Spearman ρ = 0.549, p = 0.003, n = 27; Figure 3).

**Figure 3:**
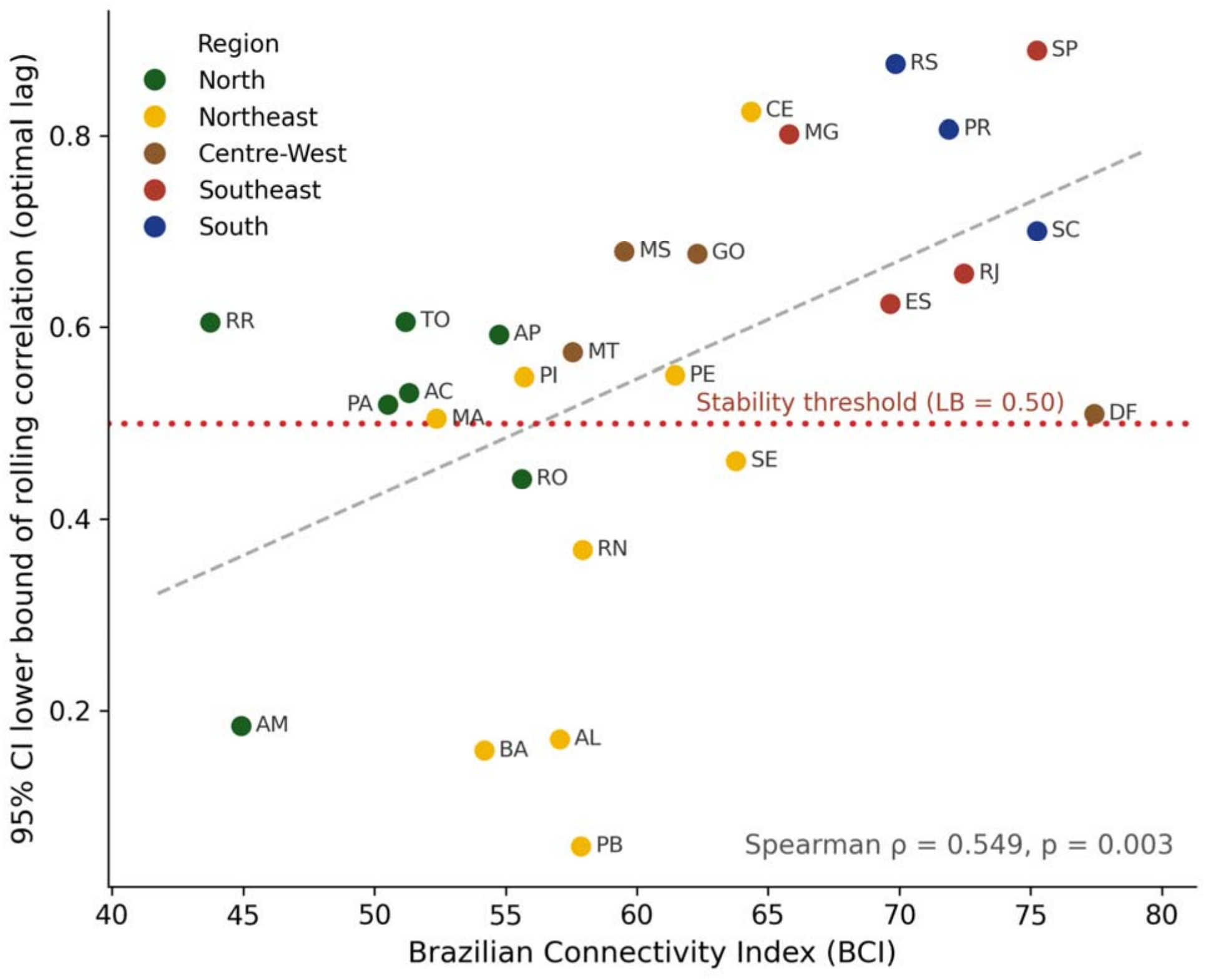
Digital connectivity and stability of the GT–PHC correlation across Brazilian states. BCI against the 95% CI lower bound (CI-LB) of the rolling Pearson correlation at each state’s optimal lag. Each point is a federative unit, labelled by its official IBGE abbreviation and colored by macro-region. The dashed line shows a linear trend for visual reference only (the association was tested using Spearman’s rank correlation). The dotted red horizontal line marks the stability threshold (CI-LB = 0.50).

The 20 states with a stable association in at least one category (CI-LB ≥ 0.50) had a median BCI of 61.9, compared with 57.1 for the 7 states with no stable association in any category (AL, AM, BA, PB, RN, RO and SE), all located in the North and Northeast regions. There were exceptions in both directions. The Federal District (DF), with the highest BCI in the country (77.4), reached only marginal stability (CI-LB = 0.510, Drugs), and Sergipe (SE), the state with the highest BCI among the 7 without a stable association (63.8; CI-LB = 0.461, Diseases), had a higher BCI than 11 of the 20 states with one. Conversely, Roraima (RR), with the lowest BCI (43.7), showed a stable association (CI-LB = 0.605, Diseases). The geographic distribution of the BCI is shown in Figure S3, and the BCI and stability parameters of each state’s optimal category are given in Table S1.

In summary, digital connectivity was associated with, but did not fully account for, the stability of the correlation between GT and PHC series. Because correlation reflects simultaneous changes over the whole period and can be weakened by periods of misalignment, we next examined whether episodes of increased GT search activity coincided with episodes of increased ILI-related PHC encounters, including in states where the correlation was not stable.

### Concordance between GT and PHC growth signals

To assess whether GT also showed growth during periods of marked increase in PHC encounters, we compared the growth signals of the two series.

Across the 81 state–category combinations, 445 of 546 PHC growth events (81.5%) were captured by a GT growth signal within ±3 weeks. The proportions of missed PHC growth events were 21.1% for Diseases, 19.2% for Symptoms and 15.2% for Drugs. Diseases, Symptoms and Drugs, respectively, showed a sensitivity of 78.9%, 80.8% and 84.8%; specificity, 88.8%, 91.0% and 86.9%; PPV, 80.8%, 85.0% and 79.6%; and NPV, 53.4%, 54.6% and 53.5% (<u>Table S2</u>). Conversely, some GT growth signals occurred more than 3 weeks after any PHC growth event: 19.2% for Diseases, 15.0% for Symptoms and 20.4% for Drugs.

Most matched GT growth signals occurred in the same week as the PHC growth event or up to three weeks before it (62.2% of PHC growth events for Diseases, 57.1% for Symptoms and 66.3% for Drugs). Signals in the three weeks after the event were more frequent in Symptoms (23.6% of events), followed by Drugs (18.5%) and Diseases (16.7%) (<u>Table S2</u>; distribution by state in <u>Figure S</u>4).

As expected, PHC growth events were more likely to be captured by a GT growth signal where the correlation was stable (Table 2; sensitivity 87.8% vs 76.9%; missed 12.2% vs 23.1%; OR 2.16, 95% CI 1.32–3.62; Fisher’s exact p = 0.001; state-level permutation p = 0.003). A higher share of GT signal weeks also coincided with PHC growth signals in stable combinations (median PPV 85.3% vs 79.8%, Mann-Whitney p = 0.002). Specificity (91.2% vs 87.7%, p = 0.026) and NPV (59.2% vs 52.0%, p < 0.001) were also higher (Table S5). The direction of these differences was the same in all three term categories, although the differences in capture was statistically significant only for Symptoms (91.5% vs 75.6%, p = 0.015; Diseases p = 0.069; Drugs p = 0.304; Table S4).

**Table 2:**
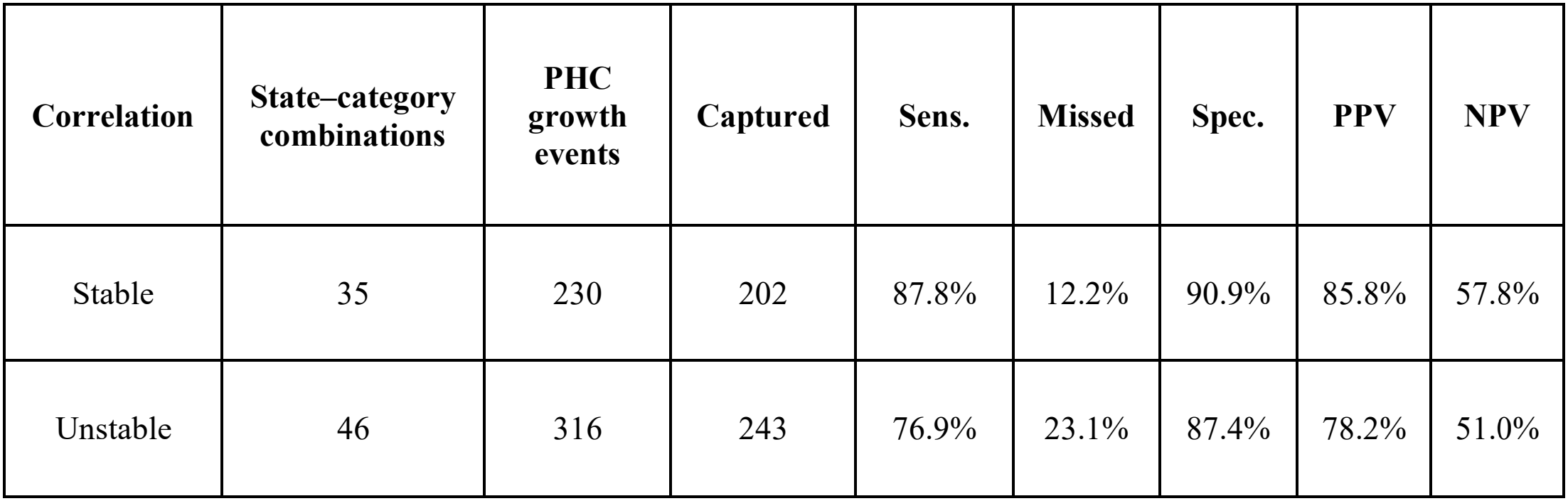
Agreement between GT and PHC growth signals by stability of the rolling correlation. Stable: 95% CI lower bound ≥ 0.50 at the optimal lag. Results by term category are in Table S2, and by state and category in Table S3.

| **Correlation** | **State–category combinations** | **PHC growth events** | **Captured** | **Sens.** | **Missed** | **Spec.** | **PPV** | **NPV** |
|---|---|---|---|---|---|---|---|---|
| Stable | 35 | 230 | 202 | 87.8% | 12.2% | 90.9% | 85.8% | 57.8% |
| Unstable | 46 | 316 | 243 | 76.9% | 23.1% | 87.4% | 78.2% | 51.0% |

Figure 4 illustrates both sides of the agreement between GT and PHC growth signals in four state–category combinations with different correlation stability: whether GT captured PHC growth events (coloured circles, captured; black crosses, missed), and whether GT also signalled growth when PHC did not (purple ticks, weeks with a GT growth signal more than 3 weeks from any PHC growth event).

**Figure 4:**
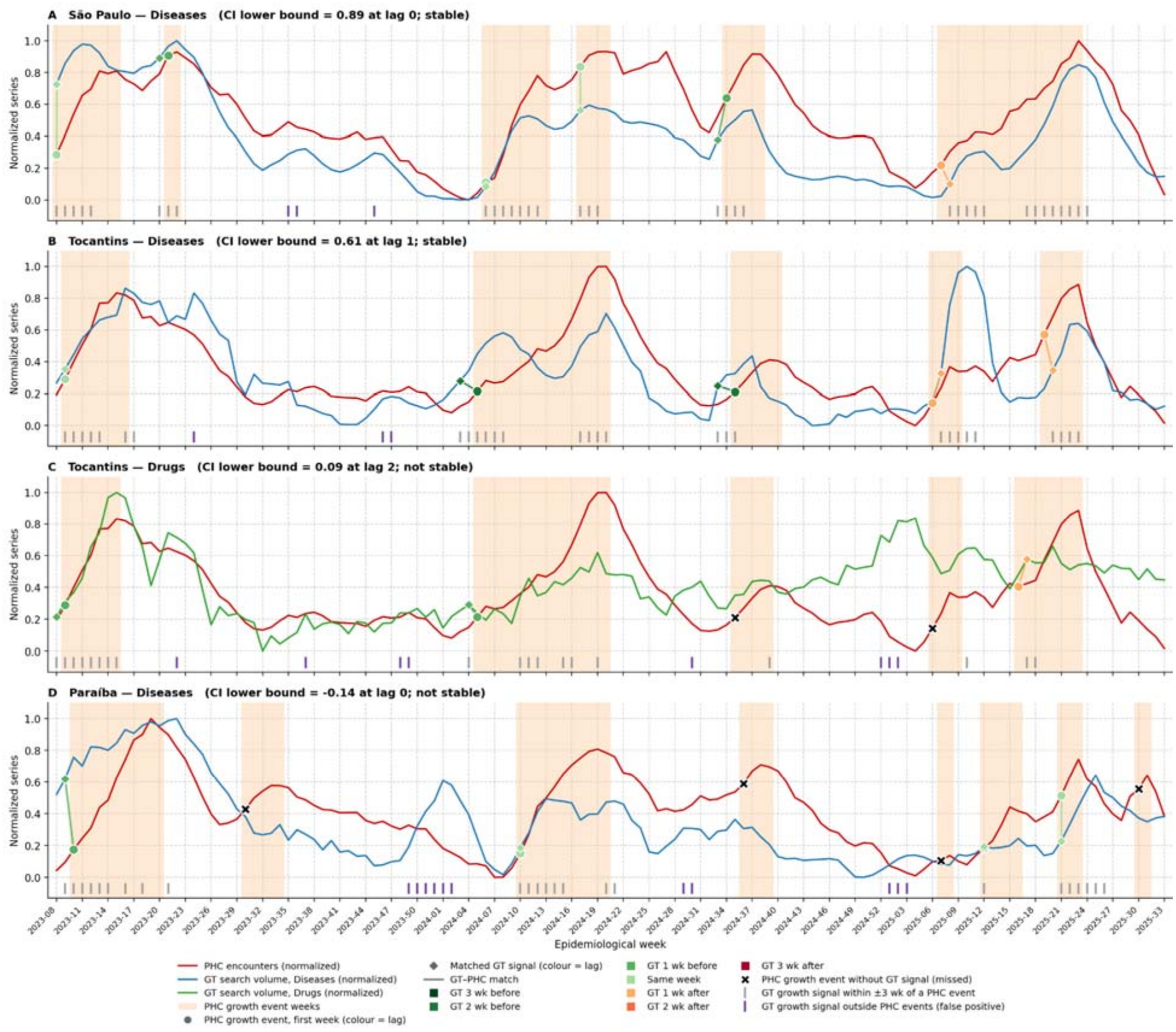
Matching of GT and PHC growth signals in four state–category combinations with different correlation stability. Panel titles give the state, term category, optimal lag and 95% CI lower bound of the median rolling correlation. Curves show the normalized series (5-week moving averages) of ILI-related PHC encounters (red) and GT search volume (blue, Diseases; green, Drugs); shaded bands mark PHC growth events. A growth signal was defined as P(γ > 0) ≥ 0.75, and each PHC growth event (marked at its first week) was matched to a GT growth signal within ±3 weeks, with the matching lag shown by colour; black crosses mark missed events. Weeks with a GT growth signal within ±3 weeks of a PHC growth event are marked in grey, and those outside this window (false positives) in purple, at the base of each panel. The series starts at EW08/2023 because the growth model requires an 8-week window.

In São Paulo (Diseases; stable), all six PHC growth events were captured by a GT growth signal within ±3 weeks (specificity 94.7%, PPV 92.1%), and only three GT signals occurred outside PHC growth events.

In Tocantins, two categories behaved differently within the same state: for Diseases (stable), all five PHC growth events were captured (specificity 95.2%, PPV 90.6%) and three GT signals occurred outside events. Drugs (not stable) missed two of five events (sensitivity 60.0%), and eight GT signals occurred outside events, mainly during a prolonged rise in GT between late 2024 and early 2025 with no PHC counterpart.

In Paraíba (Diseases; no stable association in any category), four of eight PHC growth events were missed (sensitivity 50.0%, PPV 68.6%) and eleven GT signals occurred outside PHC events, including a cluster in late 2023.

GT growth signals without a PHC counterpart therefore occurred in all four panels, but were more frequent where the correlation was not stable. Because each state has only 5–9 PHC growth events, state-level percentages should be interpreted with caution (<u>Table S3</u>).

## Discussion

In this study, we assessed whether GT series reflect weekly ILI-related PHC encounters over time across the 27 Brazilian federative units, and how far they can support situational awareness as an auxiliary indicator. GT showed a stable association with PHC encounters in at least one term category in 20 states, most often in the better-connected ones. Overall, 81.5% of PHC growth events were captured by a GT growth signal within ±3 weeks. GT signals mostly clustered in the same week or up to three weeks before the PHC growth event. Agreement was better where the correlation between the series was stable. However, as our analysis is performed at state level aggregation, the association was not stable everywhere and the absence of a GT signal was much less informative (NPV 53.8%), GT is better suited to supporting situational awareness alongside PHC data than to early detecting growth on its own.

Earlier studies presented GT mainly as an early-warning tool, with a lead-time of one to three weeks [6, 20–23]. These evaluations at regional, national or multi-country level are valuable, particularly for comparing indicators across settings, and the leads they report are plausible. However, they were obtained against notifications or confirmed cases, which accumulate diagnostic and reporting delays and are usually available at highly aggregated geographical levels [22, 24]. A delayed reference series may make the lead of GT look longer than it would against a measure closer to symptom onset. The claim of early warning is therefore only meaningful when it specifies what GT is anticipating (for example, official notification, hospital admissions or the onset of local transmission) and relative to which reference series. This matters at the local scale, where an increase in cases that is large enough to detect means that the disease has already caused several cases in the population. The key aim of an operational early warning system is to support decisions on verifying an outbreak at an early stage. Claims that GT provides early warning should therefore be made with caution [10].

At the event level, our results independently confirm those of Porcu et al. [25]. They detected more than 80% of COVID-19 waves in Lombardy with GT, with about 20% false alarms. However, the value of GT in our work lies in maintaining situational awareness. It can corroborate growth already visible in PHC data, or help when PHC data is delayed or unavailable. This value depends on context, since the seven states with no stable One explanation is that, where connectivity is lower, Google users are fewer and less representative. This likely makes search series noisier [15, 23]. Similar gradients were reported between northern and southern Italy [25], and a measles study found GT most suitable in high-income countries [26] association were all in the North and Northeast regions, and stability increased with connectivity. Connectivity, however, showed some exceptions. Roraima had the lowest BCI but a stable association. The Federal District had the highest BCI but stability only just above the threshold (CI lower bound 0.51). This suggests that other factors may also influence the relationship, such as the size and timing of local waves, local terminology and media coverage [10].

State–category combinations with a stable correlation also showed better agreement between growth signals. They had higher sensitivity, specificity, PPV and NPV. Accordingly, unstable combinations missed nearly twice as many PHC growth events as stable ones (23.1% vs 12.2%). The relationship was nonetheless imperfect. In Tocantins and Piauí, stable and unstable categories of the same state performed very differently. In Bahia, by contrast, GT captured most PHC growth events (77.8% for Diseases, 88.9% for Symptoms and 77.8% for Drugs) even without a stable association. The information provided by GT was also asymmetric. A GT signal was usually close to a PHC growth event (PPV 81.7%, 95% CI 78.9– 84.5%), but its absence was much less informative (NPV 53.8%, 95% CI 50.8–56.7%). A GT signal therefore deserves attention, but its absence does not rule out an increase in PHC encounters.

Lastly, differences between term categories were small; drug terms captured slightly more PHC growth events, possibly because searches for antipyretics or flu remedies are close to care-seeking [10], at the cost of slightly more signals outside those events. These results support a tiered use of GT during interruptions or delays in PHC data: with greater confidence in states that are stable in all three categories; prioritizing the stable category in states stable in one or two categories (for example, Diseases in Tocantins and Drugs in Piauí); and only as an attention signal, to be confirmed with PHC data, in states with no stable association.

This study has limitations. GT measures search interest, which does not necessarily reflect disease occurrence or onset. Media coverage or public concern can motivate search interest without epidemiological correspondence [15, 27]. In addition, GT values are estimated from a sample of searches, so extractions may vary slightly [28]. We obtained them through an unofficial interface and used a single extraction. We also used a predefined list of exact terms, not search topics or data-driven term selection [16]. The study period was short and post-pandemic, so COVID-19-related searches may still have affected the Diseases category. Finally, GT is available only at the state level for most of Brazil, which precludes municipal analyses.

Despite these limitations, our results support GT as a complementary indicator for situational awareness of ILI in Brazil. Its signals followed PHC events within a short window, sometimes before and sometimes after. This does not support its use as an early-warning system. Combining the stability of the correlation with the agreement of growth signals indicates in which states and term categories GT can serve as an auxiliary indicator, and with what level of confidence. It does so using open data that local health managers can access in real time.

## Conclusions

GT captured 81.5% of PHC growth events within ±3 weeks, more often where its correlation with PHC encounters was stable. It is therefore a useful open, low-cost indicator for situational awareness when PHC data are delayed or unavailable, but not an early-warning tool. Where the association is unstable, a GT signal should be confirmed with PHC or other available syndromic data.

## Acknowledgements

This work is part of the Alert-Early System of Outbreaks with Pandemic Potential (ÆSOP; http://aesop.health), an initiative under development by Brazil’s Oswaldo Cruz Foundation (Fiocruz) and the Federal University of Rio de Janeiro (UFRJ). M.B-N., P.I.P.R. are research fellows for Brazil’s National Council for Scientific and Technological Development (CNPq). Funding: The initial concept development of ÆSOP was supported by Fundação Oswaldo Cruz (Fiocruz), and implementation and expansion of the system are financially supported by the Rockefeller Foundation (grant 2023-PPI-007), awarded to M.B-N. The funders did not play any role in study design; in the collection, analysis, and interpretation of data; in the writing of the report; nor in the decision to submit the paper for publication.

## Author contributions

Conceptualization: MCSLC, RC, IM, PIPR, MBN, JFO; Data curation: LMD, MCSLC, GGC, RC, JFO; Formal analysis: LMD, MCSLC, RC, JFO; Methodology: LMD, MCSLC, WAA, RC, JFO; Visualization: LMD, MCSLC, JFO; Supervision: MBN, JFO; Writing – original draft: LMD, MCSLC, JFO; writing – review and editing: all authors. All authors read and approved the final manuscript.

## Data availability

The PHC data were obtained under an agreement with the Brazilian Ministry of Health (BMH) that does not permit sharing with third parties; requests for access should be addressed to the BMH. The GT series, the analysis code and the derived results (weekly rolling correlations and growth signals) are available at our GitHub repository [19].

