## Supplemental File for "Digital surveillance of influenza-like illness using online search trends: A nationwide cross-validation study with primary health care syndromic data"


**The PDF file includes:**

**Supplementary Figures 1 to 4**


Fig. S1: Median rolling GT–PHC encounters correlation with 95% CIs, by state, lag and term category.

Fig. S2: State-level summary of stable associations by state and term category.

Fig. S3: Brazilian Connectivity Index (BCI) by state, 2024.

Fig. S4: Timing of GT growth signals relative to PHC growth events, by state and term category.


**Supplementary Table 1 to 5**


Table S1: Temporal stability of the GT–PHC correlation by state, ordered by BCI.

Table S2: GT–PHC growth-signal concordance by term category.

Table S3: GT–PHC growth-signal concordance by state: (a) Diseases, (b) Symptoms, (c) Drugs.

Table S4: Capture of PHC growth events by correlation stability and term category.

Table S5: Concordance metrics by correlation stability.


**Supplementary Text 1 to 2**


Text S1: Processing and normalization of Google Trends data.

Text S2: Bayesian exponential growth model: priors and sampling.

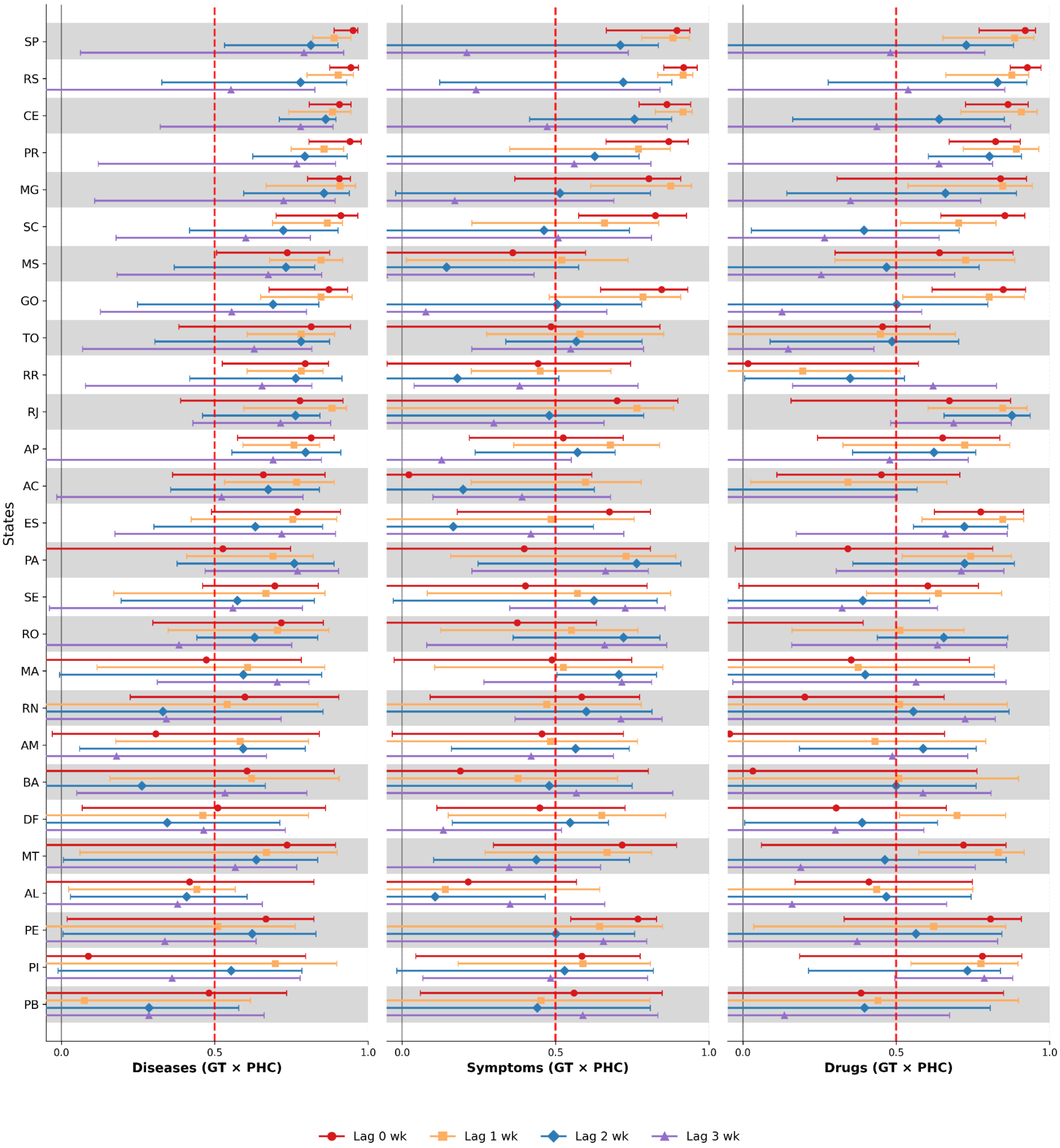


**Fig. S1: Median rolling GT–PHC correlation with 95% bootstrap CIs, by state, lag and term category.** Each point represents the median correlation over the study period; horizontal bars show the 95% CI. Colours indicate the lag applied to the GT series: red (lag 0), orange (1-week lag), blue (2-week lag), purple (3-week lag). The vertical dashed line marks the stability threshold ($\rho = 0.50$). States are ordered by CI lower bound at the optimal lag for the Diseases category. The x-axis is truncated at −0.05; intervals extending below it are cut.

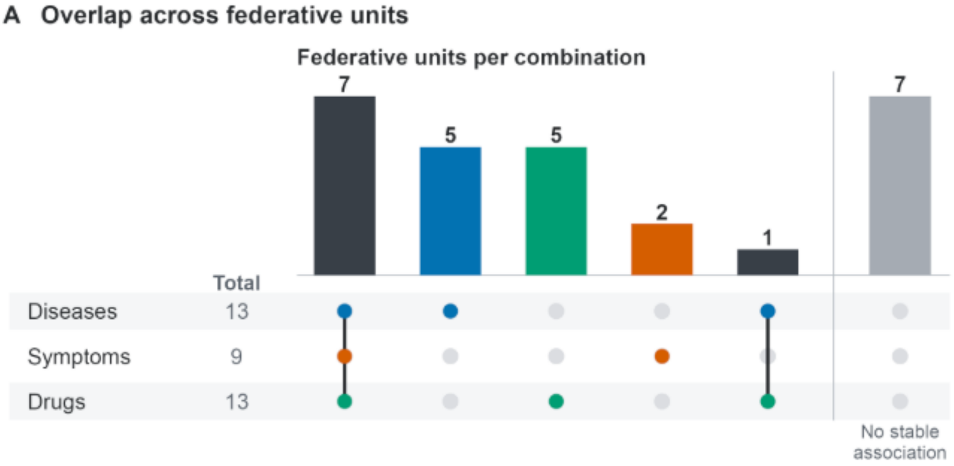



**B Stable associations by state and macro-region**

| Macro-region | State | Diseases | Symptoms | Drugs |
| --- | --- | --- | --- | --- |
| **North** | AC | ● | — | — |
| | AM | — | — | — |
| | AP | ● | — | — |
| | PA | — | — | ● |
| | RO | — | — | — |
| | RR | ● | — | — |
| | TO | ● | — | — |
| **Northeast** | AL | — | — | — |
| | BA | — | — | — |
| | CE | ● | ● | ● |
| | MA | — | ● | — |
| | PB | — | — | — |
| | PE | — | ● | — |
| | PI | — | — | ● |
| | RN | — | — | — |
| | SE | — | — | — |
| **Centre-West** | DF | — | — | ● |
| | GO | ● | ● | ● |
| | MS | ● | — | — |
| | MT | — | — | ● |
| **Southeast** | ES | — | — | ● |
| | MG | ● | ● | ● |
| | RJ | ● | — | ● |
| | SP | ● | ● | ● |
| **South** | PR | ● | ● | ● |
| | RS | ● | ● | ● |
| | SC | ● | ● | ● |

Fig. S2: State-level summary of stable temporal associations between GT search categories and ILI-related PHC encounters, after lag shifting (0–3 weeks). Each row represents one of Brazil's 27 federative units. A coloured bar indicates a stable association (95% CI-LB of the median rolling Pearson correlation $\geq 0.50$ at the optimal lag for that state–category combination); light-grey bars indicate no stable association. Squares to the left of each state abbreviation indicate its macro-region. States with no stable association in any category are shaded grey. States are ordered by the combination of categories in which they are stable and, within each group, by macro-region.

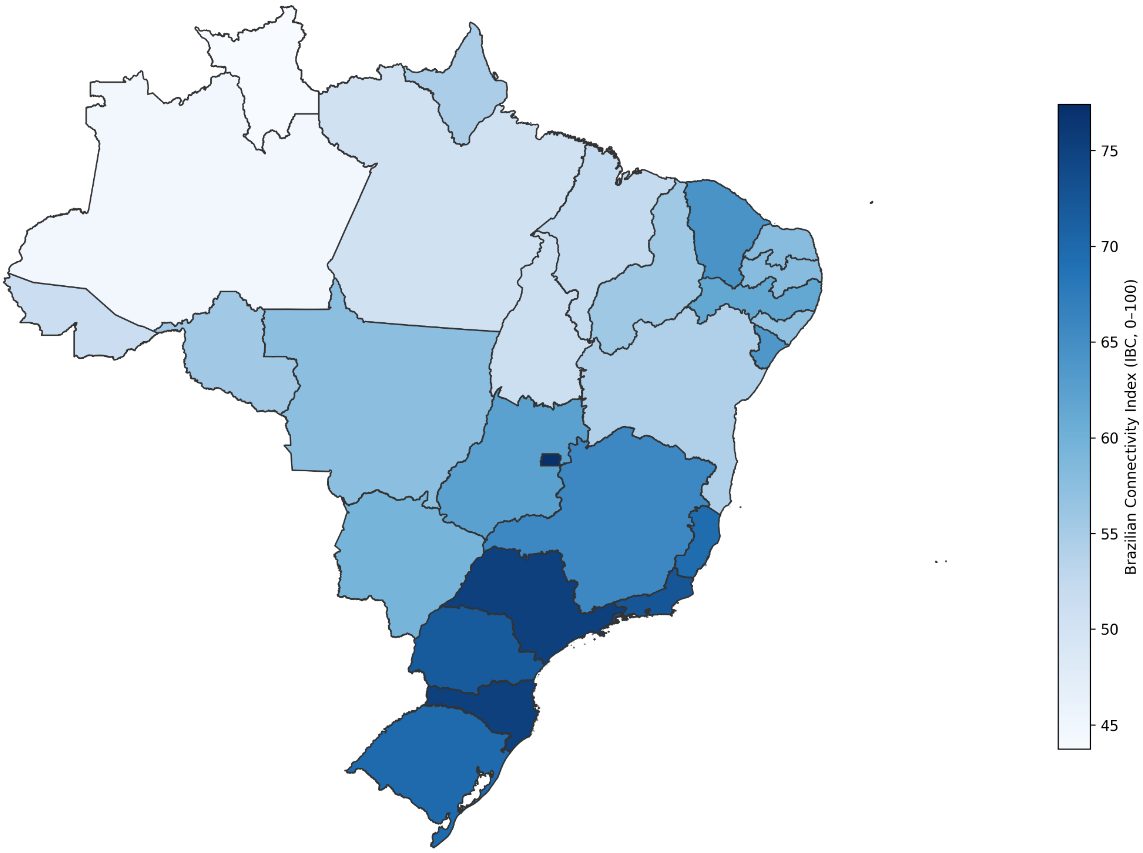


**Fig. S3: Brazilian Connectivity Index (BCI) by state, 2024.** Darker shades indicate higher scores (0–100 scale), i.e. better technological infrastructure and telecommunications coverage.

**A**

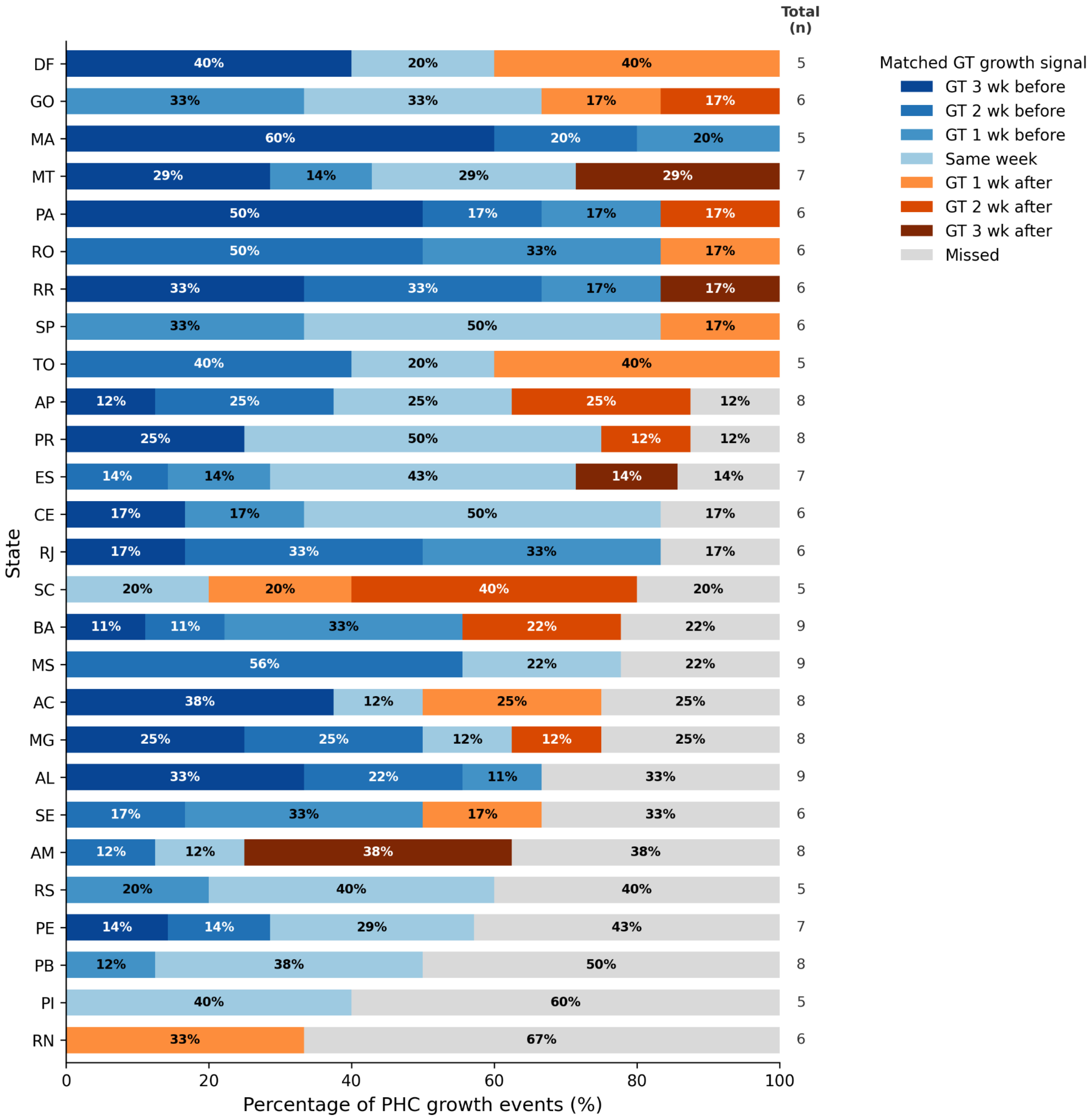

Total (n)
DF 40% 20% 40% 5
GO 33% 33% 17% 17% 6
MA 60% 20% 20% 5
MT 29% 14% 29% 29% 7
PA 50% 17% 17% 17% 6
RO 50% 33% 17% 6
RR 33% 33% 17% 17% 6
SP 33% 50% 17% 6
TO 40% 20% 40% 5
AP 12% 25% 25% 25% 12% 8
PR 25% 50% 12% 12% 8
ES 14% 14% 43% 14% 14% 7
CE 17% 17% 50% 17% 6
RJ 17% 33% 33% 17% 6
SC 20% 20% 40% 20% 5
BA 11% 11% 33% 22% 22% 9
MS 56% 22% 22% 9
AC 38% 12% 25% 25% 8
MG 25% 25% 12% 12% 25% 8
AL 33% 22% 11% 33% 9
SE 17% 33% 17% 33% 6
AM 12% 12% 38% 38% 8
RS 20% 40% 40% 5
PE 14% 14% 29% 43% 7
PB 12% 38% 50% 8
PI 40% 60% 5
RN 33% 67% 6
State
0 20 40 60 80 100
Percentage of PHC growth events (%)
Matched GT growth signal
GT 3 wk before
GT 2 wk before
GT 1 wk before
Same week
GT 1 wk after
GT 2 wk after
GT 3 wk after
Missed


**B**

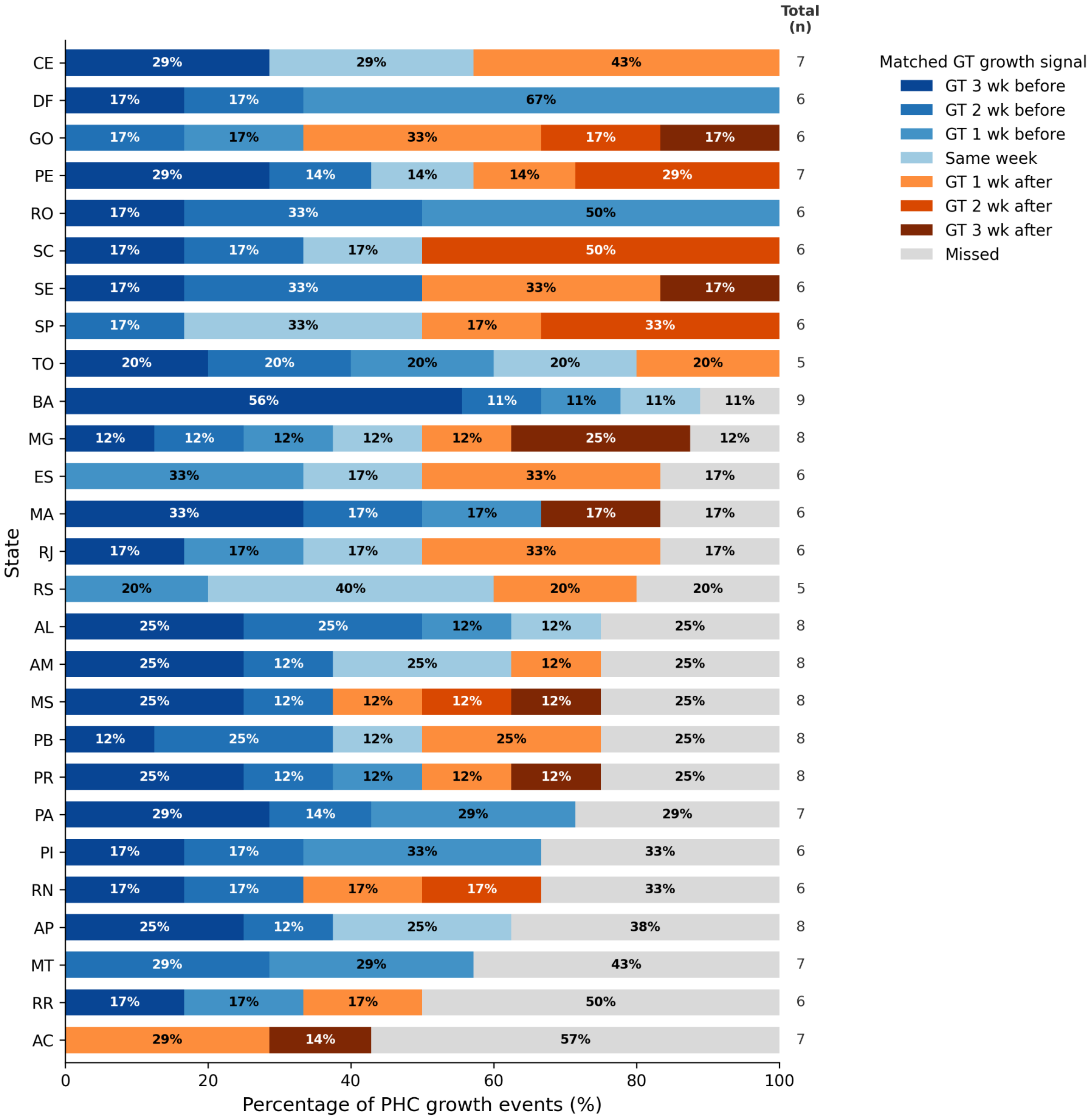

Total (n)
CE 29% 29% 43% 7
DF 17% 17% 67% 6
GO 17% 17% 33% 17% 17% 6
PE 29% 14% 14% 14% 29% 7
RO 17% 33% 50% 6
SC 17% 17% 17% 50% 6
SE 17% 33% 33% 17% 6
SP 17% 33% 17% 33% 6
TO 20% 20% 20% 20% 20% 5
BA 56% 11% 11% 11% 11% 9
MG 12% 12% 12% 12% 12% 25% 12% 8
ES 33% 17% 33% 17% 6
MA 33% 17% 17% 17% 17% 6
RJ 17% 17% 17% 33% 17% 6
RS 20% 40% 20% 20% 5
AL 25% 25% 12% 12% 25% 8
AM 25% 12% 25% 12% 25% 8
MS 25% 12% 12% 12% 12% 25% 8
PB 12% 25% 12% 25% 25% 8
PR 25% 12% 12% 12% 12% 25% 8
PA 29% 14% 29% 29% 7
PI 17% 17% 33% 33% 6
RN 17% 17% 17% 17% 33% 6
AP 25% 12% 25% 38% 8
MT 29% 29% 43% 7
RR 17% 17% 17% 50% 6
AC 29% 14% 57% 7
0 20 40 60 80 100
Percentage of PHC growth events (%)
State
Matched GT growth signal
GT 3 wk before
GT 2 wk before
GT 1 wk before
Same week
GT 1 wk after
GT 2 wk after
GT 3 wk after
Missed


**C**

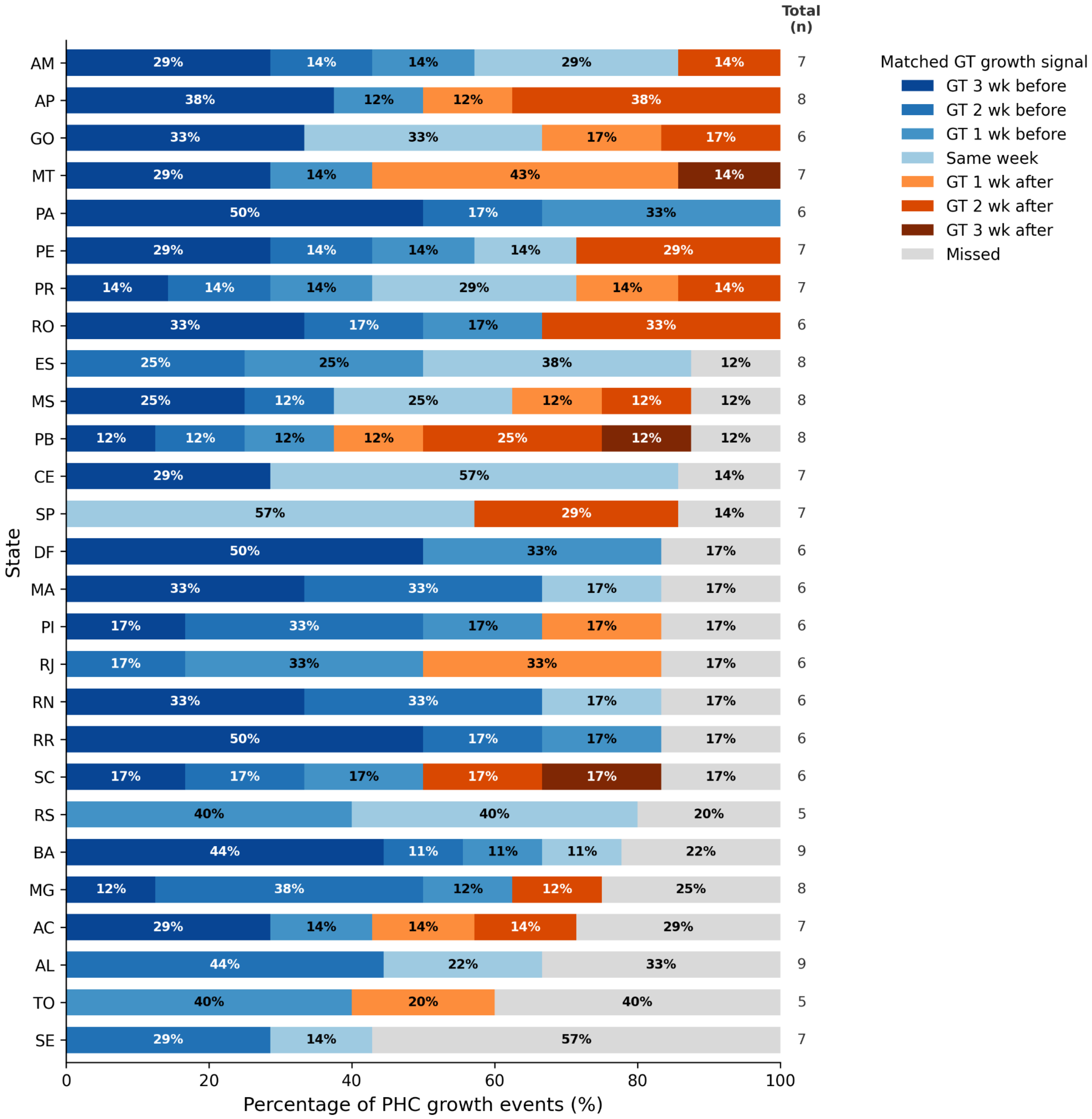


**Fig. S4: Timing of GT growth signals relative to PHC growth events, by state: (A) Diseases, (B) Symptoms, (C) Drugs.** Each bar represents 100% of the PHC growth events (identified by first week) in the state, segmented by the lag of the matched GT growth signal: 3, 2 or 1 weeks before the event (shades of blue, from darkest to lightest), same week (light blue), 1, 2 or 3 weeks after the event (shades of orange, from lightest to darkest), and no GT growth signal within ±3 weeks (missed, grey). Each GT growth signal was matched to at most one PHC growth event, giving priority to signals preceding or coinciding with the event. Total (n): number of PHC growth events in the state. States are ordered by decreasing sensitivity (percentage of PHC growth events with a matched GT growth signal), with ties in alphabetical order. Because each state has only 5–9 PHC growth events, state-level percentages should be interpreted with caution.

**Table S1: Temporal stability of the GT–PHC correlation by state, after lag optimization and at lag 0, ordered by BCI (descending).** Optimal category: GT term category with the highest CI lower bound, across all categories and lags (0–3 weeks) or at lag 0 only; Lag*: number of weeks by which the GT series was lagged (GT at week $t-k$ paired with PHC at week $t$; 0 = synchronous); LB: lower bound of the 95% CI of the median rolling Pearson correlation over the study period; Stable: LB $\geq$ 0.50. Spearman correlation between BCI and LB: $\rho = 0.549$ ($p = 0.003$) after lag optimization and $\rho = 0.597$ ($p = 0.001$) at lag 0.

| State | BCI | Optimal category | Lag* | LB (95% CI) | Stable | Optimal category, lag 0 | LB (95% CI), lag 0 | Stable, lag 0 |
|---|---|---|---|---|---|---|---|---|
| DF | 77.41 | Drugs | 1 | 0.510 | Yes | Symptoms | 0.113 | No |
| SC | 75.23 | Diseases | 0 | 0.700 | Yes | Diseases | 0.700 | Yes |
| SP | 75.23 | Diseases | 0 | 0.889 | Yes | Diseases | 0.889 | Yes |
| RJ | 72.46 | Drugs | 2 | 0.656 | Yes | Diseases | 0.389 | No |
| PR | 71.88 | Diseases | 0 | 0.807 | Yes | Diseases | 0.807 | Yes |
| RS | 69.84 | Diseases | 0 | 0.875 | Yes | Diseases | 0.875 | Yes |
| ES | 69.64 | Drugs | 0 | 0.625 | Yes | Drugs | 0.625 | Yes |
| MG | 65.79 | Diseases | 0 | 0.802 | Yes | Diseases | 0.802 | Yes |
| CE | 64.34 | Symptoms | 1 | 0.825 | Yes | Diseases | 0.807 | Yes |
| SE | 63.77 | Diseases | 0 | 0.461 | No | Diseases | 0.461 | No |
| GO | 62.29 | Diseases | 0 | 0.677 | Yes | Diseases | 0.677 | Yes |
| PE | 61.44 | Symptoms | 0 | 0.550 | Yes | Symptoms | 0.550 | Yes |
| MS | 59.51 | Diseases | 1 | 0.679 | Yes | Diseases | 0.506 | Yes |
| RN | 57.92 | Symptoms | 3 | 0.368 | No | Diseases | 0.224 | No |
| PB | 57.86 | Symptoms | 0 | 0.059 | No | Symptoms | 0.059 | No |
| MT | 57.56 | Drugs | 1 | 0.574 | Yes | Symptoms | 0.298 | No |
| AL | 57.06 | Drugs | 0 | 0.170 | No | Drugs | 0.170 | No |
| PI | 55.71 | Drugs | 1 | 0.548 | Yes | Drugs | 0.185 | No |

| State | BCI | Optimal category | Lag* | LB (95% CI) | Stable | Optimal category, lag 0 | LB (95% CI), lag 0 | Stable, lag 0 |
|---|---|---|---|---|---|---|---|---|
| RO | 55.60 | Diseases | 2 | 0.442 | No | Diseases | 0.298 | No |
| AP | 54.74 | Diseases | 1 | 0.592 | Yes | Diseases | 0.574 | Yes |
| BA | 54.18 | Diseases | 1 | 0.159 | No | Diseases | -0.157 | No |
| MA | 52.36 | Symptoms | 2 | 0.505 | Yes | Symptoms | -0.026 | No |
| AC | 51.32 | Diseases | 1 | 0.532 | Yes | Diseases | 0.362 | No |
| TO | 51.18 | Diseases | 1 | 0.606 | Yes | Diseases | 0.383 | No |
| PA | 50.52 | Drugs | 1 | 0.520 | Yes | Drugs | -0.025 | No |
| AM | 44.92 | Drugs | 2 | 0.184 | No | Diseases | -0.030 | No |
| RR | 43.74 | Diseases | 1 | 0.605 | Yes | Diseases | 0.525 | Yes |

**Table S2: GT–PHC growth-signal concordance by term category.** Each PHC growth event (identified by its first week) was matched to at most one GT growth signal within ±3 weeks, giving priority to signals preceding or coinciding with the event. Total: number of PHC growth events, summed over the 27 states; Before (1–3 wk), Same week and After: PHC growth events matched to a GT growth signal occurring 1–3 weeks before, in the same week as, or 1, 2 or 3 weeks after the event; Missed: PHC growth events with no GT growth signal within ±3 weeks. Sens.: sensitivity (event level); Spec.: specificity; PPV: positive predictive value; NPV: negative predictive value (week level, according to whether each week lay within ±3 weeks of a PHC growth event and whether GT flagged growth in that week).

| Category | Total | Before (1–3 wk) | Same week | After 1 wk | After 2 wk | After 3 wk | Missed | Sens. | Spec. | PPV | NPV |
|---|---|---|---|---|---|---|---|---|---|---|---|
| Diseases | 180 | 76 (42.2%) | 36 (20.0%) | 13 (7.2%) | 10 (5.6%) | 7 (3.9%) | 38 (21.1%) | 78.9% | 88.8% | 80.8% | 53.4% |
| Symptoms | 182 | 85 (46.7%) | 19 (10.4%) | 25 (13.7%) | 10 (5.5%) | 8 (4.4%) | 35 (19.2%) | 80.8% | 91.0% | 85.0% | 54.6% |
| Drugs | 184 | 94 (51.1%) | 28 (15.2%) | 13 (7.1%) | 18 (9.8%) | 3 (1.6%) | 28 (15.2%) | 84.8% | 86.9% | 79.6% | 53.5% |

**Table S3: GT–PHC growth-signal concordance by state: (a) Diseases, (b) Symptoms, (c) Drugs.** Total: number of PHC growth events in the state; Before, Same week and After: PHC growth events matched to a GT growth signal occurring 1–3 weeks before, in the same week, or 1–3 weeks after the event; Missed: PHC growth events with no GT growth signal within ±3 weeks. Sens.: sensitivity (event level); Spec.: specificity; PPV: positive predictive value; NPV: negative predictive value (week level). Stable association (Fig. S2): whether the state–category combination showed a stable rolling correlation (95% CI lower bound $\geq 0.50$ at the optimal lag). Because each state has only 5–9 PHC growth events, state-level percentages should be interpreted with caution.

(a) Diseases

| State | Total | Before (1–3 wk) | Same week | After 1 wk | After 2 wk | After 3 wk | Missed | Sens. | Spec. | PPV | NPV | Stable association (Fig. S2) |
|---|---|---|---|---|---|---|---|---|---|---|---|---|
| AC | 8 | 3 (37.5%) | 1 (12.5%) | 2 (25.0%) | 0 (0.0%) | 0 (0.0%) | 2 (25.0%) | 75.0% | 78.6% | 79.5% | 38.4% | Yes |
| AL | 9 | 6 (66.7%) | 0 (0.0%) | 0 (0.0%) | 0 (0.0%) | 0 (0.0%) | 3 (33.3%) | 66.7% | 76.2% | 66.7% | 32.0% | No |
| AM | 8 | 1 (12.5%) | 1 (12.5%) | 0 (0.0%) | 0 (0.0%) | 3 (37.5%) | 3 (37.5%) | 62.5% | 94.5% | 84.2% | 46.8% | No |
| AP | 8 | 3 (37.5%) | 2 (25.0%) | 0 (0.0%) | 2 (25.0%) | 0 (0.0%) | 1 (12.5%) | 87.5% | 87.5% | 78.8% | 50.5% | Yes |
| BA | 9 | 5 (55.6%) | 0 (0.0%) | 0 (0.0%) | 2 (22.2%) | 0 (0.0%) | 2 (22.2%) | 77.8% | 93.3% | 90.0% | 42.0% | No |
| CE | 6 | 2 (33.3%) | 3 (50.0%) | 0 (0.0%) | 0 (0.0%) | 0 (0.0%) | 1 (16.7%) | 83.3% | 84.6% | 74.4% | 60.4% | Yes |
| DF | 5 | 2 (40.0%) | 1 (20.0%) | 2 (40.0%) | 0 (0.0%) | 0 (0.0%) | 0 (0.0%) | 100.0% | 93.8% | 83.9% | 75.8% | No |
| ES | 7 | 2 (28.6%) | 3 (42.9%) | 0 (0.0%) | 0 (0.0%) | 1 (14.3%) | 1 (14.3%) | 85.7% | 79.3% | 70.0% | 51.1% | No |
| GO | 6 | 2 (33.3%) | 2 (33.3%) | 1 (16.7%) | 1 (16.7%) | 0 (0.0%) | 0 (0.0%) | 100.0% | 88.7% | 82.9% | 61.8% | Yes |
| MA | 5 | 5 (100.0%) | 0 (0.0%) | 0 (0.0%) | 0 (0.0%) | 0 (0.0%) | 0 (0.0%) | 100.0% | 81.9% | 64.9% | 63.4% | No |
| MG | 8 | 4 (50.0%) | 1 (12.5%) | 0 (0.0%) | 1 (12.5%) | 0 (0.0%) | 2 (25.0%) | 75.0% | 94.2% | 91.2% | 51.0% | Yes |

| State | Total | Before (1–3 wk) | Same week | After 1 wk | After 2 wk | After 3 wk | Missed | Sens. | Spec. | PPV | NPV | Stable association (Fig. S2) |
|---|---|---|---|---|---|---|---|---|---|---|---|---|
| MS | 9 | 5 (55.6%) | 2 (22.2%) | 0 (0.0%) | 0 (0.0%) | 0 (0.0%) | 2 (22.2%) | 77.8% | 100.0% | 100.0% | 46.9% | Yes |
| MT | 7 | 3 (42.9%) | 2 (28.6%) | 0 (0.0%) | 0 (0.0%) | 2 (28.6%) | 0 (0.0%) | 100.0% | 91.8% | 86.1% | 59.6% | No |
| PA | 6 | 5 (83.3%) | 0 (0.0%) | 0 (0.0%) | 1 (16.7%) | 0 (0.0%) | 0 (0.0%) | 100.0% | 88.7% | 81.1% | 59.1% | No |
| PB | 8 | 1 (12.5%) | 3 (37.5%) | 0 (0.0%) | 0 (0.0%) | 0 (0.0%) | 4 (50.0%) | 50.0% | 76.1% | 68.6% | 36.8% | No |
| PE | 7 | 2 (28.6%) | 2 (28.6%) | 0 (0.0%) | 0 (0.0%) | 0 (0.0%) | 3 (42.9%) | 57.1% | 86.2% | 72.4% | 49.5% | No |
| PI | 5 | 0 (0.0%) | 2 (40.0%) | 0 (0.0%) | 0 (0.0%) | 0 (0.0%) | 3 (60.0%) | 40.0% | 84.1% | 54.5% | 49.1% | No |
| PR | 8 | 2 (25.0%) | 4 (50.0%) | 0 (0.0%) | 1 (12.5%) | 0 (0.0%) | 1 (12.5%) | 87.5% | 92.7% | 88.6% | 53.7% | Yes |
| RJ | 6 | 5 (83.3%) | 0 (0.0%) | 0 (0.0%) | 0 (0.0%) | 0 (0.0%) | 1 (16.7%) | 83.3% | 90.5% | 84.2% | 62.0% | Yes |
| RN | 6 | 0 (0.0%) | 0 (0.0%) | 2 (33.3%) | 0 (0.0%) | 0 (0.0%) | 4 (66.7%) | 33.3% | 82.8% | 64.3% | 47.1% | No |
| RO | 6 | 5 (83.3%) | 0 (0.0%) | 1 (16.7%) | 0 (0.0%) | 0 (0.0%) | 0 (0.0%) | 100.0% | 84.7% | 76.3% | 54.3% | No |
| RR | 6 | 5 (83.3%) | 0 (0.0%) | 0 (0.0%) | 0 (0.0%) | 1 (16.7%) | 0 (0.0%) | 100.0% | 85.7% | 79.1% | 62.1% | Yes |

| State | Total | Before (1–3 wk) | Same week | After 1 wk | After 2 wk | After 3 wk | Missed | Sens. | Spec. | PPV | NPV | Stable association (Fig. S2) |
|---|---|---|---|---|---|---|---|---|---|---|---|---|
| RS | 5 | 1 (20.0%) | 2 (40.0%) | 0 (0.0%) | 0 (0.0%) | 0 (0.0%) | 2 (40.0%) | 60.0% | 98.4% | 96.7% | 61.0% | Yes |
| SC | 5 | 0 (0.0%) | 1 (20.0%) | 1 (20.0%) | 2 (40.0%) | 0 (0.0%) | 1 (20.0%) | 80.0% | 95.1% | 90.6% | 59.2% | Yes |
| SE | 6 | 3 (50.0%) | 0 (0.0%) | 1 (16.7%) | 0 (0.0%) | 0 (0.0%) | 2 (33.3%) | 66.7% | 93.1% | 85.7% | 52.9% | No |
| SP | 6 | 2 (33.3%) | 3 (50.0%) | 1 (16.7%) | 0 (0.0%) | 0 (0.0%) | 0 (0.0%) | 100.0% | 94.7% | 92.1% | 58.7% | Yes |
| TO | 5 | 2 (40.0%) | 1 (20.0%) | 2 (40.0%) | 0 (0.0%) | 0 (0.0%) | 0 (0.0%) | 100.0% | 95.2% | 90.6% | 61.2% | Yes |

(b) Symptoms

| State | Total | Before (1–3 wk) | Same week | After 1 wk | After 2 wk | After 3 wk | Missed | Sens. | Spec. | PPV | NPV | Stable association (Fig. S2) |
|---|---|---|---|---|---|---|---|---|---|---|---|---|
| AC | 7 | 0 (0.0%) | 0 (0.0%) | 2 (28.6%) | 0 (0.0%) | 1 (14.3%) | 4 (57.1%) | 42.9% | 66.0% | 50.0% | 34.4% | No |
| AL | 8 | 5 (62.5%) | 1 (12.5%) | 0 (0.0%) | 0 (0.0%) | 0 (0.0%) | 2 (25.0%) | 75.0% | 93.2% | 90.6% | 41.8% | No |
| AM | 8 | 3 (37.5%) | 2 (25.0%) | 1 (12.5%) | 0 (0.0%) | 0 (0.0%) | 2 (25.0%) | 75.0% | 90.7% | 82.1% | 48.0% | No |
| AP | 8 | 3 (37.5%) | 2 (25.0%) | 0 (0.0%) | 0 (0.0%) | 0 (0.0%) | 3 (37.5%) | 62.5% | 80.0% | 60.7% | 43.1% | No |

| State | Total | Before (1–3 wk) | Same week | After 1 wk | After 2 wk | After 3 wk | Missed | Sens. | Spec. | PPV | NPV | Stable association (Fig. S2) |
|---|---|---|---|---|---|---|---|---|---|---|---|---|
| BA | 9 | 7 (77.8%) | 1 (11.1%) | 0 (0.0%) | 0 (0.0%) | 0 (0.0%) | 1 (11.1%) | 88.9% | 93.3% | 91.4% | 44.2% | No |
| CE | 7 | 2 (28.6%) | 2 (28.6%) | 3 (42.9%) | 0 (0.0%) | 0 (0.0%) | 0 (0.0%) | 100.0% | 87.7% | 84.1% | 58.1% | Yes |
| DF | 6 | 6 (100.0%) | 0 (0.0%) | 0 (0.0%) | 0 (0.0%) | 0 (0.0%) | 0 (0.0%) | 100.0% | 91.5% | 82.4% | 67.7% | No |
| ES | 6 | 2 (33.3%) | 1 (16.7%) | 2 (33.3%) | 0 (0.0%) | 0 (0.0%) | 1 (16.7%) | 83.3% | 95.3% | 89.7% | 60.4% | No |
| GO | 6 | 2 (33.3%) | 0 (0.0%) | 2 (33.3%) | 1 (16.7%) | 1 (16.7%) | 0 (0.0%) | 100.0% | 82.0% | 73.8% | 56.8% | Yes |
| MA | 6 | 4 (66.7%) | 0 (0.0%) | 0 (0.0%) | 0 (0.0%) | 1 (16.7%) | 1 (16.7%) | 83.3% | 86.2% | 75.7% | 60.2% | Yes |
| MG | 8 | 3 (37.5%) | 1 (12.5%) | 1 (12.5%) | 0 (0.0%) | 2 (25.0%) | 1 (12.5%) | 87.5% | 100.0% | 100.0% | 53.1% | Yes |
| MS | 8 | 3 (37.5%) | 0 (0.0%) | 1 (12.5%) | 1 (12.5%) | 1 (12.5%) | 2 (25.0%) | 75.0% | 98.1% | 96.3% | 50.5% | No |
| MT | 7 | 4 (57.1%) | 0 (0.0%) | 0 (0.0%) | 0 (0.0%) | 0 (0.0%) | 3 (42.9%) | 57.1% | 93.5% | 86.2% | 57.4% | No |
| PA | 7 | 5 (71.4%) | 0 (0.0%) | 0 (0.0%) | 0 (0.0%) | 0 (0.0%) | 2 (28.6%) | 71.4% | 81.8% | 77.3% | 52.3% | No |
| PB | 8 | 3 (37.5%) | 1 (12.5%) | 2 (25.0%) | 0 (0.0%) | 0 (0.0%) | 2 (25.0%) | 75.0% | 100.0% | 100.0% | 46.0% | No |
| PE | 7 | 3 (42.9%) | 1 (14.3%) | 1 (14.3%) | 2 (28.6%) | 0 (0.0%) | 0 (0.0%) | 100.0% | 89.8% | 82.9% | 55.8% | Yes |

| State | Total | Before (1–3 wk) | Same week | After 1 wk | After 2 wk | After 3 wk | Missed | Sens. | Spec. | PPV | NPV | Stable association (Fig. S2) |
|---|---|---|---|---|---|---|---|---|---|---|---|---|
| PI | 6 | 4 (66.7%) | 0 (0.0%) | 0 (0.0%) | 0 (0.0%) | 0 (0.0%) | 2 (33.3%) | 66.7% | 95.3% | 88.5% | 58.7% | No |
| PR | 8 | 4 (50.0%) | 0 (0.0%) | 1 (12.5%) | 0 (0.0%) | 1 (12.5%) | 2 (25.0%) | 75.0% | 100.0% | 100.0% | 54.3% | Yes |
| RJ | 6 | 2 (33.3%) | 1 (16.7%) | 2 (33.3%) | 0 (0.0%) | 0 (0.0%) | 1 (16.7%) | 83.3% | 88.9% | 81.1% | 60.2% | No |
| RN | 6 | 2 (33.3%) | 0 (0.0%) | 1 (16.7%) | 1 (16.7%) | 0 (0.0%) | 2 (33.3%) | 66.7% | 96.6% | 92.9% | 54.9% | No |
| RO | 6 | 6 (100.0%) | 0 (0.0%) | 0 (0.0%) | 0 (0.0%) | 0 (0.0%) | 0 (0.0%) | 100.0% | 93.4% | 87.5% | 58.2% | No |
| RR | 6 | 2 (33.3%) | 0 (0.0%) | 1 (16.7%) | 0 (0.0%) | 0 (0.0%) | 3 (50.0%) | 50.0% | 90.3% | 78.6% | 54.9% | No |
| RS | 5 | 1 (20.0%) | 2 (40.0%) | 1 (20.0%) | 0 (0.0%) | 0 (0.0%) | 1 (20.0%) | 80.0% | 100.0% | 100.0% | 63.5% | Yes |
| SC | 6 | 2 (33.3%) | 1 (16.7%) | 0 (0.0%) | 3 (50.0%) | 0 (0.0%) | 0 (0.0%) | 100.0% | 98.4% | 97.4% | 65.2% | Yes |
| SE | 6 | 3 (50.0%) | 0 (0.0%) | 2 (33.3%) | 0 (0.0%) | 1 (16.7%) | 0 (0.0%) | 100.0% | 86.2% | 80.0% | 55.6% | No |
| SP | 6 | 1 (16.7%) | 2 (33.3%) | 1 (16.7%) | 2 (33.3%) | 0 (0.0%) | 0 (0.0%) | 100.0% | 94.7% | 92.3% | 59.3% | Yes |
| TO | 5 | 3 (60.0%) | 1 (20.0%) | 1 (20.0%) | 0 (0.0%) | 0 (0.0%) | 0 (0.0%) | 100.0% | 85.7% | 79.5% | 62.8% | No |

(c) Drugs

| State | Total | Before (1–3 wk) | Same week | After 1 wk | After 2 wk | After 3 wk | Missed | Sens. | Spec. | PPV | NPV | Stable association (Fig. S2) |
|---|---|---|---|---|---|---|---|---|---|---|---|---|
| AC | 7 | 3 (42.9%) | 0 (0.0%) | 1 (14.3%) | 1 (14.3%) | 0 (0.0%) | 2 (28.6%) | 71.4% | 82.4% | 64.0% | 40.0% | No |
| AL | 9 | 4 (44.4%) | 2 (22.2%) | 0 (0.0%) | 0 (0.0%) | 0 (0.0%) | 3 (33.3%) | 66.7% | 90.7% | 88.2% | 40.6% | No |
| AM | 7 | 4 (57.1%) | 2 (28.6%) | 0 (0.0%) | 1 (14.3%) | 0 (0.0%) | 0 (0.0%) | 100.0% | 85.2% | 75.0% | 55.3% | No |
| AP | 8 | 4 (50.0%) | 0 (0.0%) | 1 (12.5%) | 3 (37.5%) | 0 (0.0%) | 0 (0.0%) | 100.0% | 88.7% | 77.8% | 45.6% | No |
| BA | 9 | 6 (66.7%) | 1 (11.1%) | 0 (0.0%) | 0 (0.0%) | 0 (0.0%) | 2 (22.2%) | 77.8% | 84.1% | 82.5% | 41.1% | No |
| CE | 7 | 2 (28.6%) | 4 (57.1%) | 0 (0.0%) | 0 (0.0%) | 0 (0.0%) | 1 (14.3%) | 85.7% | 84.2% | 80.9% | 57.8% | Yes |
| DF | 6 | 5 (83.3%) | 0 (0.0%) | 0 (0.0%) | 0 (0.0%) | 0 (0.0%) | 1 (16.7%) | 83.3% | 91.5% | 82.4% | 67.7% | Yes |
| ES | 8 | 4 (50.0%) | 3 (37.5%) | 0 (0.0%) | 0 (0.0%) | 0 (0.0%) | 1 (12.5%) | 87.5% | 88.0% | 85.4% | 49.4% | Yes |
| GO | 6 | 2 (33.3%) | 2 (33.3%) | 1 (16.7%) | 1 (16.7%) | 0 (0.0%) | 0 (0.0%) | 100.0% | 77.8% | 70.8% | 59.8% | Yes |
| MA | 6 | 4 (66.7%) | 1 (16.7%) | 0 (0.0%) | 0 (0.0%) | 0 (0.0%) | 1 (16.7%) | 83.3% | 81.5% | 70.0% | 58.9% | No |
| MG | 8 | 5 (62.5%) | 0 (0.0%) | 0 (0.0%) | 1 (12.5%) | 0 (0.0%) | 2 (25.0%) | 75.0% | 94.2% | 92.3% | 53.8% | Yes |
| MS | 8 | 3 (37.5%) | 2 (25.0%) | 1 (12.5%) | 1 (12.5%) | 0 (0.0%) | 1 (12.5%) | 87.5% | 82.0% | 76.9% | 45.1% | No |

| State | Total | Before (1–3 wk) | Same week | After 1 wk | After 2 wk | After 3 wk | Missed | Sens. | Spec. | PPV | NPV | Stable association (Fig. S2) |
|---|---|---|---|---|---|---|---|---|---|---|---|---|
| MT | 7 | 3 (42.9%) | 0 (0.0%) | 3 (42.9%) | 0 (0.0%) | 1 (14.3%) | 0 (0.0%) | 100.0% | 85.2% | 71.9% | 53.1% | Yes |
| PA | 6 | 6 (100.0%) | 0 (0.0%) | 0 (0.0%) | 0 (0.0%) | 0 (0.0%) | 0 (0.0%) | 100.0% | 88.7% | 82.1% | 60.4% | Yes |
| PB | 8 | 3 (37.5%) | 0 (0.0%) | 1 (12.5%) | 2 (25.0%) | 1 (12.5%) | 1 (12.5%) | 87.5% | 71.1% | 66.7% | 35.2% | No |
| PE | 7 | 4 (57.1%) | 1 (14.3%) | 0 (0.0%) | 2 (28.6%) | 0 (0.0%) | 0 (0.0%) | 100.0% | 83.1% | 76.2% | 55.7% | No |
| PI | 6 | 4 (66.7%) | 0 (0.0%) | 1 (16.7%) | 0 (0.0%) | 0 (0.0%) | 1 (16.7%) | 83.3% | 85.7% | 78.6% | 61.4% | Yes |
| PR | 7 | 3 (42.9%) | 2 (28.6%) | 1 (14.3%) | 1 (14.3%) | 0 (0.0%) | 0 (0.0%) | 100.0% | 100.0% | 100.0% | 59.1% | Yes |
| RJ | 6 | 3 (50.0%) | 0 (0.0%) | 2 (33.3%) | 0 (0.0%) | 0 (0.0%) | 1 (16.7%) | 83.3% | 85.5% | 78.6% | 60.2% | Yes |
| RN | 6 | 4 (66.7%) | 1 (16.7%) | 0 (0.0%) | 0 (0.0%) | 0 (0.0%) | 1 (16.7%) | 83.3% | 88.3% | 80.6% | 56.4% | No |
| RO | 6 | 4 (66.7%) | 0 (0.0%) | 0 (0.0%) | 2 (33.3%) | 0 (0.0%) | 0 (0.0%) | 100.0% | 77.4% | 62.2% | 51.6% | No |
| RR | 6 | 5 (83.3%) | 0 (0.0%) | 0 (0.0%) | 0 (0.0%) | 0 (0.0%) | 1 (16.7%) | 83.3% | 86.4% | 79.5% | 56.0% | No |
| RS | 5 | 2 (40.0%) | 2 (40.0%) | 0 (0.0%) | 0 (0.0%) | 0 (0.0%) | 1 (20.0%) | 80.0% | 92.8% | 86.1% | 68.1% | Yes |
| SC | 6 | 3 (50.0%) | 0 (0.0%) | 0 (0.0%) | 1 (16.7%) | 1 (16.7%) | 1 (16.7%) | 83.3% | 95.2% | 91.9% | 63.4% | Yes |

| State | Total | Before (1–3 wk) | Same week | After 1 wk | After 2 wk | After 3 wk | Missed | Sens. | Spec. | PPV | NPV | Stable association (Fig. S2) |
|---|---|---|---|---|---|---|---|---|---|---|---|---|
| SE | 7 | 2 (28.6%) | 1 (14.3%) | 0 (0.0%) | 0 (0.0%) | 0 (0.0%) | 4 (57.1%) | 42.9% | 96.0% | 92.0% | 45.7% | No |
| SP | 7 | 0 (0.0%) | 4 (57.1%) | 0 (0.0%) | 2 (28.6%) | 0 (0.0%) | 1 (14.3%) | 85.7% | 91.2% | 85.3% | 54.2% | Yes |
| TO | 5 | 2 (40.0%) | 0 (0.0%) | 1 (20.0%) | 0 (0.0%) | 0 (0.0%) | 2 (40.0%) | 60.0% | 87.1% | 70.4% | 52.4% | No |

**Table S4:** Capture of PHC growth events by correlation stability and term category.

| Term category | Combinations (stable / unstable) | Events captured, stable n/N (%) | Events captured, unstable n/N (%) | Missed events (stable vs unstable) | Fisher exact p-value |
|---|---|---|---|---|---|
| Diseases | 13 / 14 | 73/86 (84.9%) | 69/94 (73.4%) | 15.1% vs 26.6% | 0.069 |
| Symptoms | 9 / 18 | 54/59 (91.5%) | 93/123 (75.6%) | 8.5% vs 24.4% | 0.015 |
| Drugs | 13 / 14 | 75/85 (88.2%) | 81/99 (81.8%) | 11.8% vs 18.2% | 0.304 |
| **All categories** | **35 / 46** | **202/230 (87.8%)** | **243/316 (76.9%)** | **12.2% vs 23.1%** | **<0.001** |

**Table S5:** Concordance metrics by correlation stability. Median of each metric across state–category combinations, stable vs unstable (number of combinations in brackets); p-values from the two-sided Mann-Whitney U test.

| Metric | All categories (35 vs 46) | Diseases (13 vs 14) | Drugs (13 vs 14) | Symptoms (9 vs 18) |
| --- | --- | --- | --- | --- |
| Sensitivity | 85.7% vs 77.8%; $p = 0.011$ | 83.3% vs 72.2%; $p = 0.276$ | 85.7% vs 83.3%; $p = 0.413$ | 100.0% vs 75.0%; $p = 0.022$ |
| Specificity | 91.2% vs 87.7%; $p = 0.026$ | 92.7% vs 85.5%; $p = 0.042$ | 88.7% vs 84.7%; $p = 0.042$ | 94.7% vs 92.4%; $p = 0.328$ |
| PPV | 85.3% vs 79.8%; $p = 0.002$ | 88.6% vs 74.4%; $p = 0.007$ | 82.4% vs 76.6%; $p = 0.024$ | 92.3% vs 84.3%; $p = 0.198$ |
| NPV | 59.2% vs 52.0%; $p < 0.001$ | 59.2% vs 50.3%; $p = 0.139$ | 59.8% vs 48.7%; $p = 0.001$ | 58.1% vs 54.9%; $p = 0.111$ |

#### Supplementary Text 1

Processing and normalization of Google Trends data

The raw search-volume data retrieved from Google Trends underwent aggregation, normalization and smoothing to make them analytically comparable with the ILI-related primary health care (PHC) encounter data. The procedure consisted of the following steps: 1) **Weekly thematic aggregation:** data were first filtered for the federative unit of interest. Then, the search volumes of all terms belonging to the same semantic category (e.g., symptoms or drugs) were summed week by week, yielding an aggregated total search-volume series; 2) **Peak scaling:** Because the sum of several terms exceeds the original Google Trends scale, the aggregated series was first rescaled relative to its peak in the study period: each weekly value was divided by the maximum value of the series and multiplied by 100, so that the category's peak corresponds to an index of 100; 3) **Min–max normalization:** To ensure that all time series (the GT category series) were comparable and anchored to the same range, min–max normalization to a 0–100 scale was applied. This step sets the week of lowest interest in each series to exactly 0. 4) **Moving-average smoothing:** Given the high variability inherent to internet search series, a simple moving average with a 5-week window was applied to the normalized series.

### Supplementary Text 2

Bayesian exponential growth model: priors and sampling

Growth signals were estimated with the Bayesian exponential growth model described in Kogan et al. (reference 17 of the main text), applied separately to each state's weekly (unsmoothed) GT category-level series and to its weekly ILI-related PHC encounters per 10,000 inhabitants. The procedure consisted of the following steps:

1. **Rescaling:** Each series was min–max rescaled over the whole study period to the interval [1, 2], so that all values are positive and comparable across states and categories.
2. **Sliding windows:** The model was fitted within sliding windows of 8 weeks with a 1-week step. Within each window, the series was assumed to follow $y(t) = \beta \cdot e^{\gamma(t - t_0)} + \varepsilon(t)$, where $\beta$ is a scaling parameter, $\gamma$ the growth rate, $t_0$ the first week of the window and $\varepsilon(t) \sim N(0, \sigma^2)$.
3. **Priors:** Uniform priors were assigned to $\beta$ (0.01 to 10) and $\gamma$ (−1 to 1), and an inverse-gamma prior with shape 4 and scale 1 to $\sigma^2$.
4. **Sampling:** The joint posterior of $\beta$ and $\gamma$ was sampled with a random-walk Metropolis–Hastings algorithm (normal proposals with standard deviations of 0.1 for $\beta$ and 0.05 for $\gamma$, constrained to the prior ranges; initial values $\beta = 1$, $\gamma = 0$, $\sigma = 1$), with 5,000 iterations, discarding the first 500 as burn-in and retaining every fifth sample. At each iteration, $\sigma^2$ was updated by Gibbs sampling from its conditional (inverse-gamma) posterior.
5. **Growth probability:** For each window, $P(\gamma > 0)$ was computed as the proportion of retained posterior samples with $\gamma > 0$ and assigned to the last week of the window, so that each weekly estimate uses only data available up to that week. A week was flagged as a growth signal when $P(\gamma > 0) \geq 0.75$. Because the first estimate requires eight weeks of data, growth-signal analyses start in February 2023.
